# Missing segments of the circle of Willis concentrate flow overload and wall shear on predictable arteries: a population study with a pulsatile circuit model

**DOI:** 10.64898/2026.12.17.26370798

**Authors:** Nitin Thota, Banu Rohit Vutukuri, Bhavin R. Sheth

## Abstract

**Background.:** The circle of Willis is often incomplete, and an incomplete circle is linked to stroke and to aneurysms at the communicating arteries. Which arteries carry abnormal flow and shear in each common variant, and how often, has not been measured across a population.

**Methods.:** We modelled the whole circle as a resistor–capacitor circuit driven by a measured carotid pressure pulse. From two living MRA datasets (Maaly 2011, Shatri 2017) we sampled one million anatomies each, with correlated vessel sizes and a sampled inlet pressure; combinations whose mean MCA, A1 or P2 flow fell outside phase-contrast MRI windows were excluded. In six variants (complete; right P1, right A1, right PCoA, ACoA, or right P1 plus ACoA absent) we measured flow overload (more than twice the flow predicted by vessel size), peak wall shear stress, Reynolds number and pulsatility. Steady and uncorrelated runs served as ablations.

**Results.:** At the mean inlet pressure every sampled anatomy gave flows within the MRI windows, so exclusions reflected pressure extremes rather than anatomy. Without per-anatomy tuning, the model’s basilar-to-ICA pulsatility ratio (0.91) matched the value in healthy elderly adults (0.92; 0.85 in young adults), and its basilar flow fell within the MRI range. When the right A1 was absent, the left A1 was overloaded in 74% (Maaly) and 86% (Shatri) of anatomies, and the ACoA carried the highest peak shear in 99% and 67% (median 45 and 21 Pa). When the right P1 was absent, the right PCoA carried the highest shear in 87–97% (26–27 Pa). MCA overload depended on the dataset: Maaly’s narrower MCAs (mean 2.50 vs 3.35 mm) led overload in five of six variants (7–29% of survivors), while Shatri’s were never overloaded. Peak Reynolds number stayed below the steady-flow transition value (maximum 1,814 vs 2,300). These results were unchanged across 13 sensitivity tests (wall stiffness, random seed, left–right correlation, inlet-pressure spread and ACoA cut-off).

**Conclusion.:** In this model, vessel dimensions from routine MRA identify which artery a given circle variant overloads. When a segment is missing, overload and peak shear move to the remaining A1 and to the communicating artery that takes over its flow, where aneurysms are clinically common; MCA overload depends on the anatomy of the dataset.

## Introduction

### Why flow in the circle matters

The circle of Willis joins the two internal carotid arteries and the basilar artery into one ring, so the flow in any segment depends on the size of every other segment. When anatomy is asymmetric, some segments carry much more flow than their size suggests. That extra load shows up as high wall shear stress, and wall shear stress is the haemodynamic quantity most closely tied to aneurysm initiation and growth: high shear with a positive spatial gradient drives initiation, while both low and high shear pathways drive growth and rupture (Meng et al., 2014). The anterior communicating artery is a common aneurysm site, and A1 asymmetry is much more common in patients with an anterior communicating aneurysm (unilateral A1 aplasia 32.1% vs 6.7% of controls; Lee et al., 2025). An incomplete circle also matters for stroke: in 976 patients without prior cerebrovascular disease, an incomplete anterior circle was associated with later anterior-circulation ischaemic stroke (HR 2.8; van Seeters et al., 2015).

### What existing models do

Models of the circle range from three-dimensional flow simulations to one-dimensional wave models and zero-dimensional (lumped) circuits. Three-dimensional models resolve the flow field but usually cover one patient and one or a few segments, and they are too costly to run over many anatomies (Kim and Tithof, 2025). One-dimensional models are cheaper and have been used to study anatomical variants and occlusions across the whole circle (Alastruey et al., 2007), and calibrated against patient flow data (Devault et al., 2008). Distensible network models have supplied flows to stenosis studies (Lorthois et al., 2000).

### Circuit models of the whole circle already exist

Hillen et al. (1988) modelled the whole circle with its afferent and efferent vessels as a steady Poiseuille resistor network. They found that it matched a more complex pulsatile, elastic model closely, and that the flow follows the principle of a Wheatstone bridge (Hillen et al., 1988). So the novelty of the present work is not the circuit model itself.

### The gap

Population-scale simulation of the circle is recent, and it has served other questions. Yuhn et al. (2022) ran 200,000 1D–0D simulations, with diameters and lengths sampled randomly within the mean ± 3 SD and unphysiological samples replaced, to train a surrogate for collateral flow and hyperperfusion after carotid stenosis. Sen et al. (2025) simulated 30,618 virtual subjects with complete and incomplete circles, to classify circle topology from pulse waves. Mut et al. (2025) built 16 circle configurations with stochastic leptomeningeal collaterals to study occlusions, and Liu et al. (2025) compared the complete circle with a missing P1 or A1 in a 0D–1D model with autoregulation, checked against Zarrinkoob et al. (2015). None of these samples anatomies from measured living MRA distributions with correlated vessel sizes, and then asks, across the common variants, which artery is overloaded for its size and how high its wall shear stress is, with the answer tested for robustness across many model assumptions. That is the gap this study fills (Table 0).

**Table 0.** Where this study sits among models of the circle of Willis.

| Study | Model | Anatomies | Screened against measured flow? | Outputs | What we add |
|---|---|---|---|---|---|
| Hillen et al., 1988 | 0D steady resistor network, whole circle | one standard anatomy | no | segment flows; Wheatstone-bridge insight | pulse, compliance, a sampled population |
| Lorthois et al., 2000; Cassot et al., 2000 | distensible network | named variants, stenoses | no | flows, stenosis shear | population, overload by artery |
| Alastruey et al., 2007 | 1D wave model, whole circle | named variants and occlusions | no | flows, pressures | million-anatomy population, shear and overload |
| Devault et al., 2008 | 0D/1D calibrated per patient | few patients | yes, per patient | flows | population scale |
| Kennedy McConnell and Payne, 2017 | 1D steady-state network with autoregulation | variants | no | collateral flow | measured-size sampling, shear |
| Yuhn et al., 2022 | 1D–0D + neural surrogate | 200,000, random sampling within mean ± 3 SD; unphysiological samples replaced | Monte Carlo on measurement error | collateral flow, hyperperfusion | living MRA marginals with correlated sizes; overload and shear per artery across six variants; robustness across 13 sensitivity tests |
| Sen et al., 2025 | 1D virtual population | 30,618 subjects | validated against in vivo waves | pulse waves for ML classification | haemodynamic load per artery |
| Mut et al., 2025 | lumped compartment model with collaterals | 16 configurations × collateral levels | no | distal pressure after occlusion | intact-flow load and shear |
| Liu et al., 2025 (preprint) | 0D–1D with autoregulation | complete, missing P1, missing A1 | yes, vs Zarrinkoob 2015 | flows, flow paths | population, shear, overload |
| Schwab et al., 2025; Lee et al., 2025 | 3D CFD, patient-specific | 14 aneurysms; clinical cohort | n/a | aneurysm wall shear | population-level frequencies |
| This study | 0D pulsatile RC circuit, whole circle | 1,000,000 per dataset, living MRA, correlated | flows checked against PC-MRI windows; independent MRI checks (PI ratio, R/L ICA, BA flow) | overload, peak shear, Re, PI per artery in six variants; 13 sensitivity tests | — |

### This study

We use a pulsatile RC circuit of the whole circle (16 segments, 7 nodes) and sample one million anatomies per stage from two living MRA datasets (Maaly and Ismail, 2011; Shatri et al., 2017), with correlated diameters. Flows are checked against the flow shares measured by phase-contrast MRI in 94 subjects; at the mean inlet pressure every sampled anatomy falls within them, so the model needs no per-anatomy tuning to give physiological flows (Zarrinkoob et al., 2015). For the anatomies that pass, we report which segments are overloaded relative to their size, peak wall shear stress, Reynolds number and pulsatility. Because the circuit is cheap to solve, the whole population can be analysed, and each result can be traced back to the network structure. The steady and uncorrelated runs are reported as ablations, showing what pulsatility and correlated diameters add.

## Methods

### 2.1 Overview

We model the circle of Willis as an electrical circuit. Each artery segment is a resistor set by its radius and length, and each junction carries a capacitor that stands for the elasticity of the vessel walls meeting there. The three inlets are driven by a measured cardiac pressure pulse. For every sampled anatomy we solve one full cardiac cycle and record the mean, peak-systolic and end-diastolic flow in each of the 16 segments. We sample one million anatomies per dataset, with vessel sizes correlated as measured, exclude combinations whose mean flows fall outside the MRI windows, and report overload, wall shear stress, Reynolds number and pulsatility in the survivors.

### 2.2 Network

The network has 16 segments: left and right ICA, PCoA, MCA, A1, A2, P2 and P1, plus a single ACoA and BA. They meet at 7 junction nodes: left and right PCA junctions, left and right ICA termini, left and right ACA junctions, and the basilar tip. Inlets are both ICAs and the BA; outlets are both MCAs, A2s and P2s. (Figure 2)

**Figure 1.**
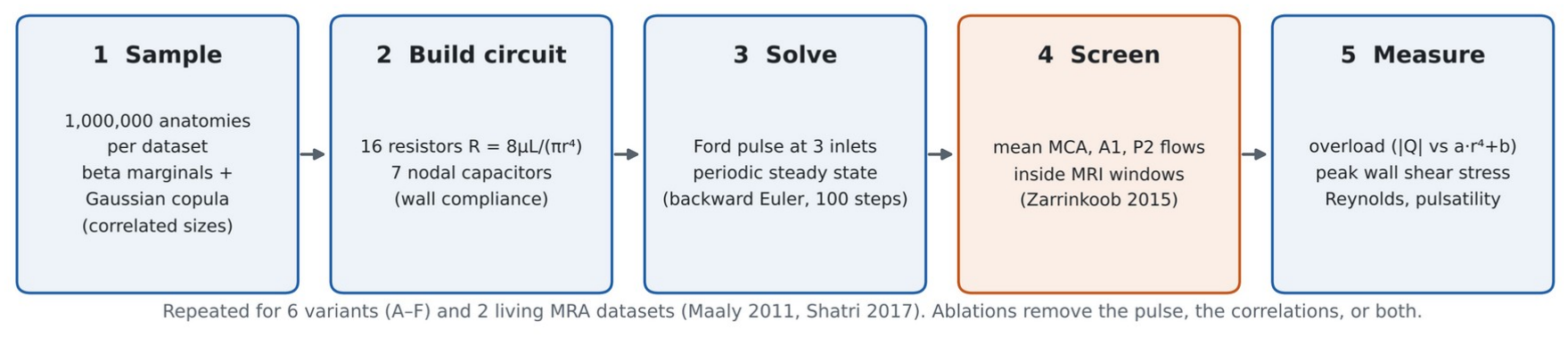
Workflow. Each living dataset is sampled one million times, each anatomy is solved as a pulsatile RC circuit, combinations whose mean flows fall outside the MRI windows are excluded; the rest are measured.

**Figure 2.**
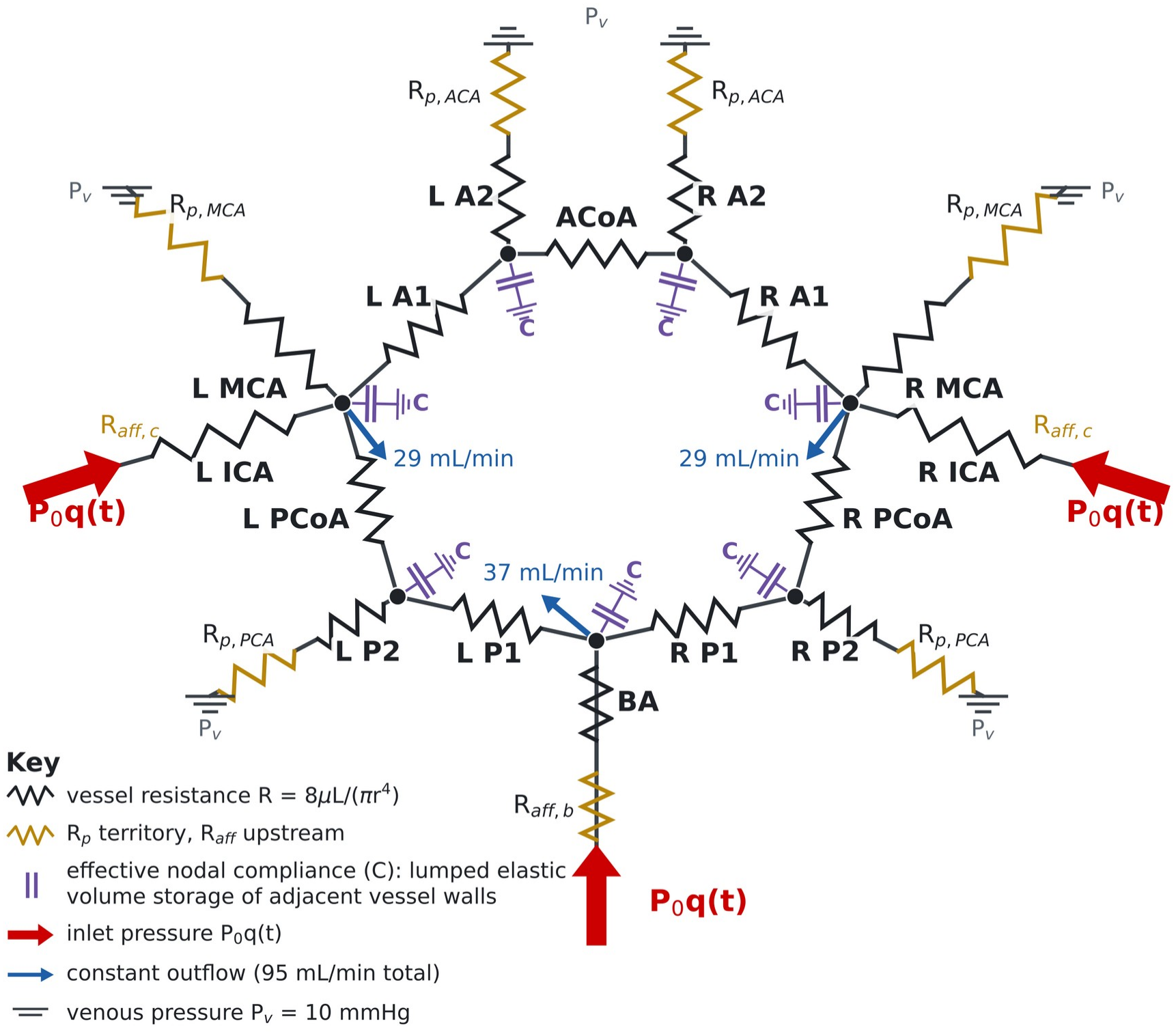
The circuit. Black zigzags are the 16 vessel resistances; gold are the afferent and peripheral resistances; purple capacitors at the 7 junctions hold the wall compliance; red arrows are the pulsatile inlet pressure P₀q(t); blue arrows are the constant small-branch outflows.

### 2.3 Geometry: two living MRA datasets

Vessel sizes come from two MRA studies of living adults: Maaly and Ismail (2011; 3D time-of-flight MRA, n = 180, diameters by age group pooled over all ages, no lengths) and Shatri et al. (2017; MRA, n = 133, inner diameters and lengths with ranges). Where a paper gave only mean and SD, the range is mean ± 2 SD. Missing cells were filled from other living studies:

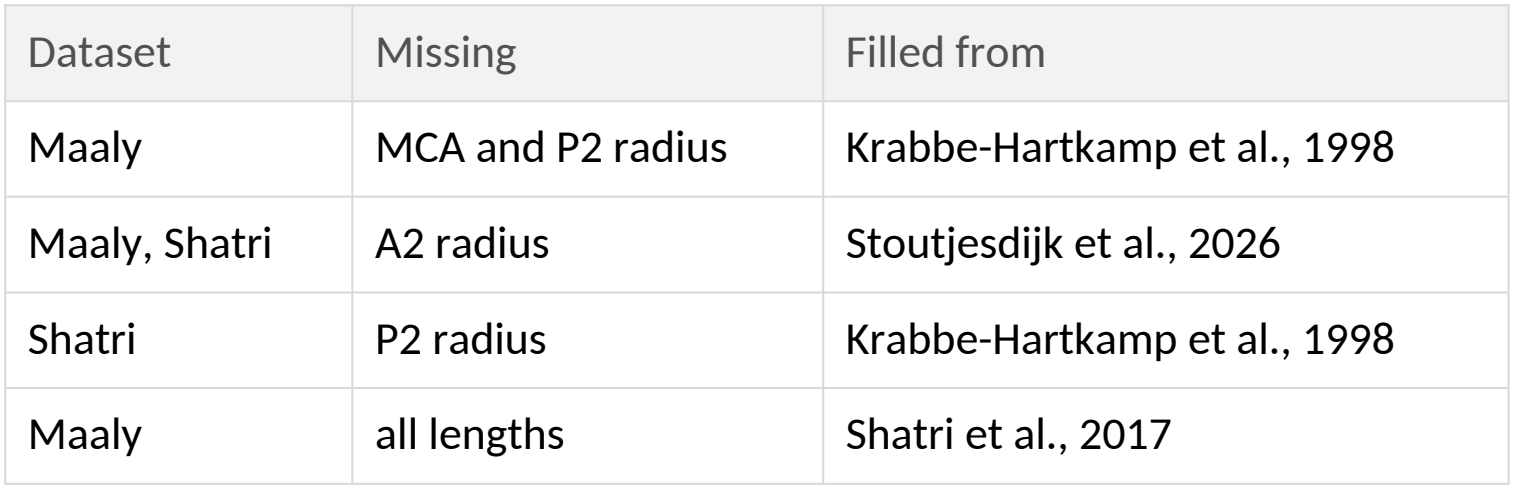

Three length cells have no living source and are stated exceptions: the ICA length is the cadaveric value of Iqbal (2013), and the A2 and P2 lengths have no source in any dataset. The modelled ICA is the short intracranial terminal segment (mean 4.6 mm); the extracranial carotid is carried by a separate afferent resistance.

Lumen diameters, mean (range) in mm:

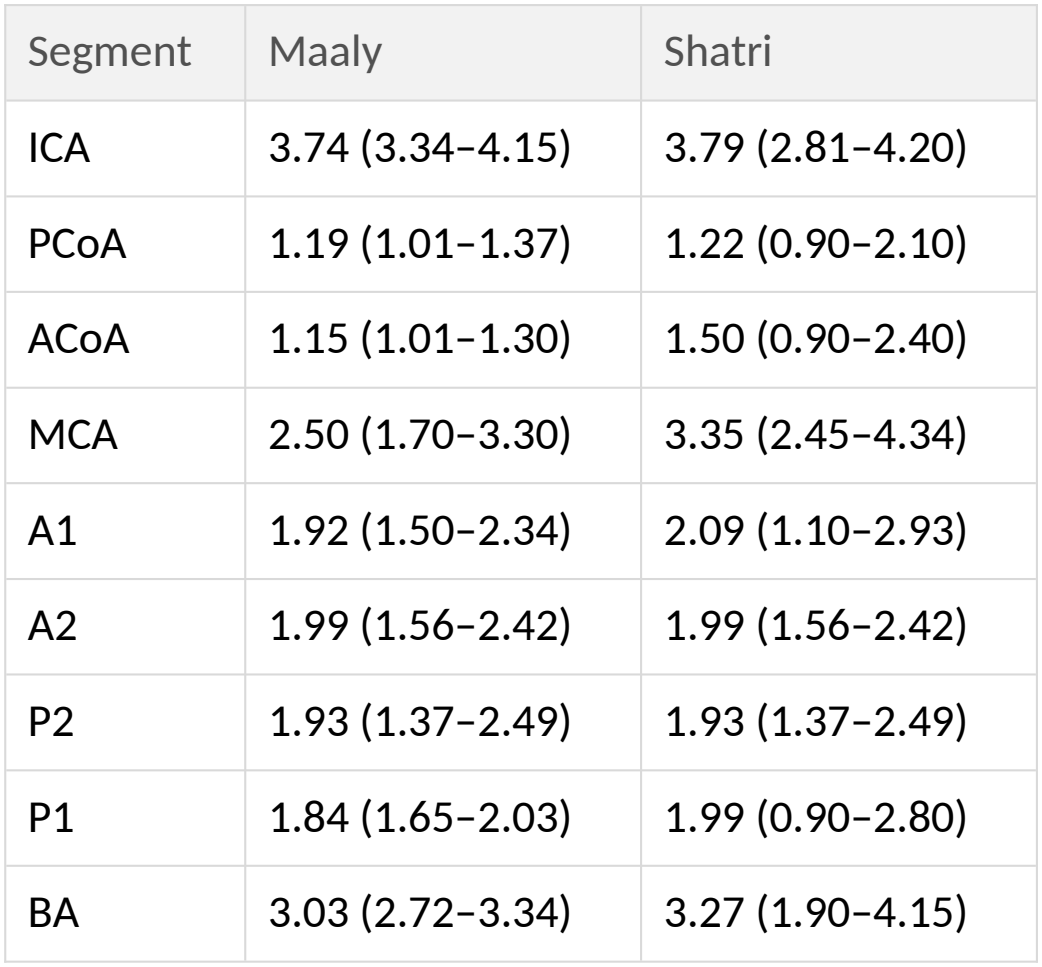

Lengths, mean (range) in mm, the same for both datasets: ICA 4.6 (2.8–7.2), PCoA 12.9 (10.0–16.4), ACoA 2.7 (0.9–4.9), MCA 15.8 (13.2–21.6), A1 14.0 (9.9–21.0), A2 11.9 (3.1–32.3), P2 23.6 (18.0–30.0), P1 6.6 (3.2–9.9), BA 30.2 (23.6–35.6).

### 2.4 Sampling with correlated vessel sizes

#### Marginals

Each radius and length is a scaled beta variable on the dataset’s [min, max] range whose mean equals the published mean:

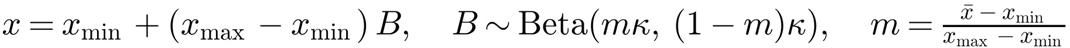

The concentration κ matches the published SD where one is given, κ = max(m(1−m)/s² − 1, 0.5) with s = SD/(x_max − x_min). Otherwise radius draws use κ from the Hillen (1986) SDs (8.3, 4.0, 5.1, 5.4, 5.1, 7.6, 4.9, 5.2, 4.2 for ICA, PCoA, ACoA, MCA, A1, A2, P2, P1, BA) and length draws use κ = 9.5. The beta form keeps every draw in range, reproduces the published mean, and allows skew (the PCoA mean lies near its minimum).

#### Correlations

Real vessel sizes are not independent, so draws are linked with a Gaussian copula: correlated standard normals z become uniforms u = Φ(z) and pass through each vessel’s beta inverse CDF, leaving every marginal unchanged. Nine vessel-to-vessel radius correlations are used (Figure 4); the ACoA and P2 are correlated with nothing; all length pairs share a flat 0.15, which has no source.

**Figure 3.**
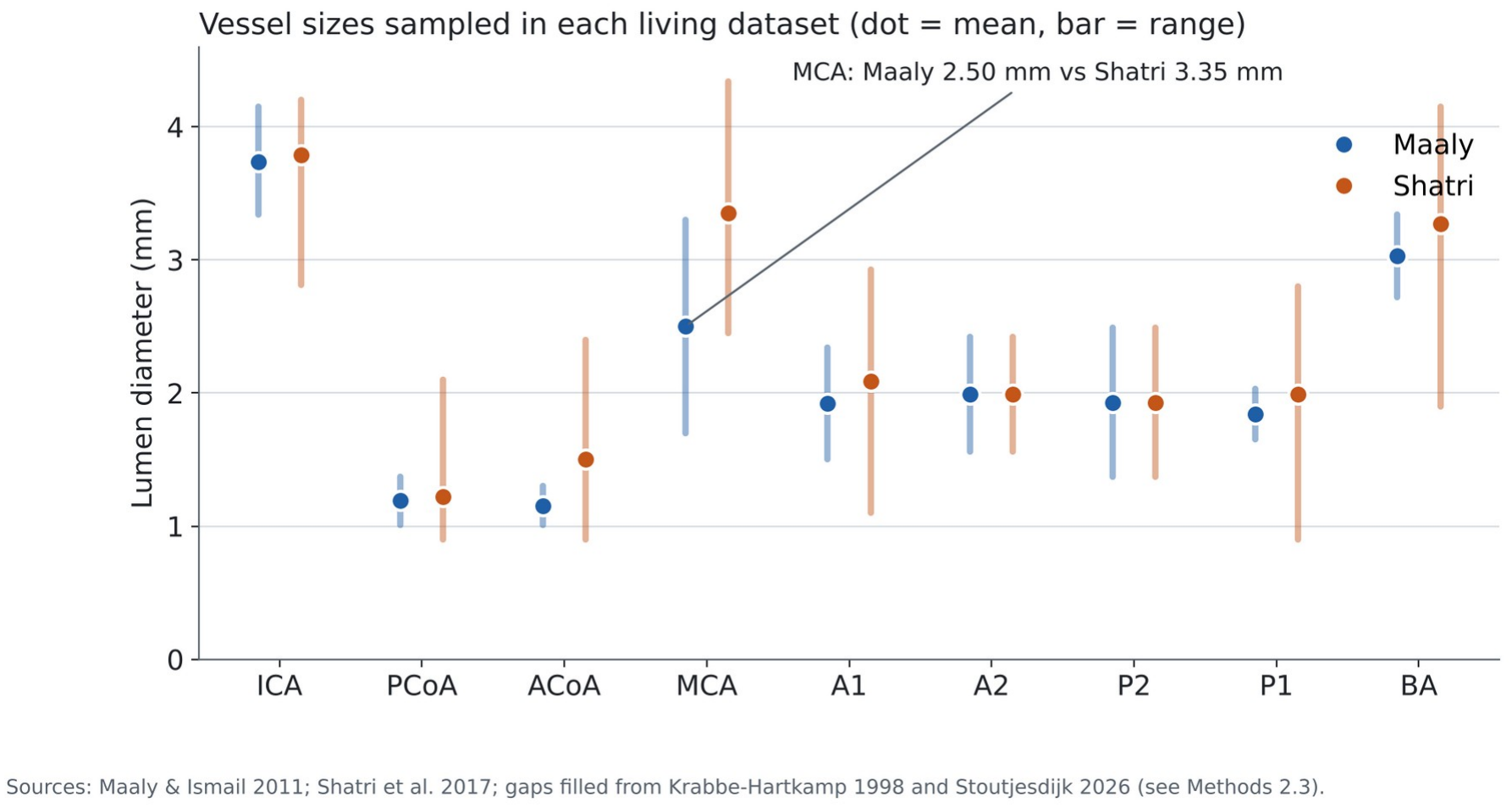
Lumen diameters sampled in each dataset (dot = mean, bar = range). The datasets agree on most vessels but Maaly’s MCA is much narrower (2.50 vs 3.35 mm), which drives the MCA result in Figure 11.

**Figure 4.**
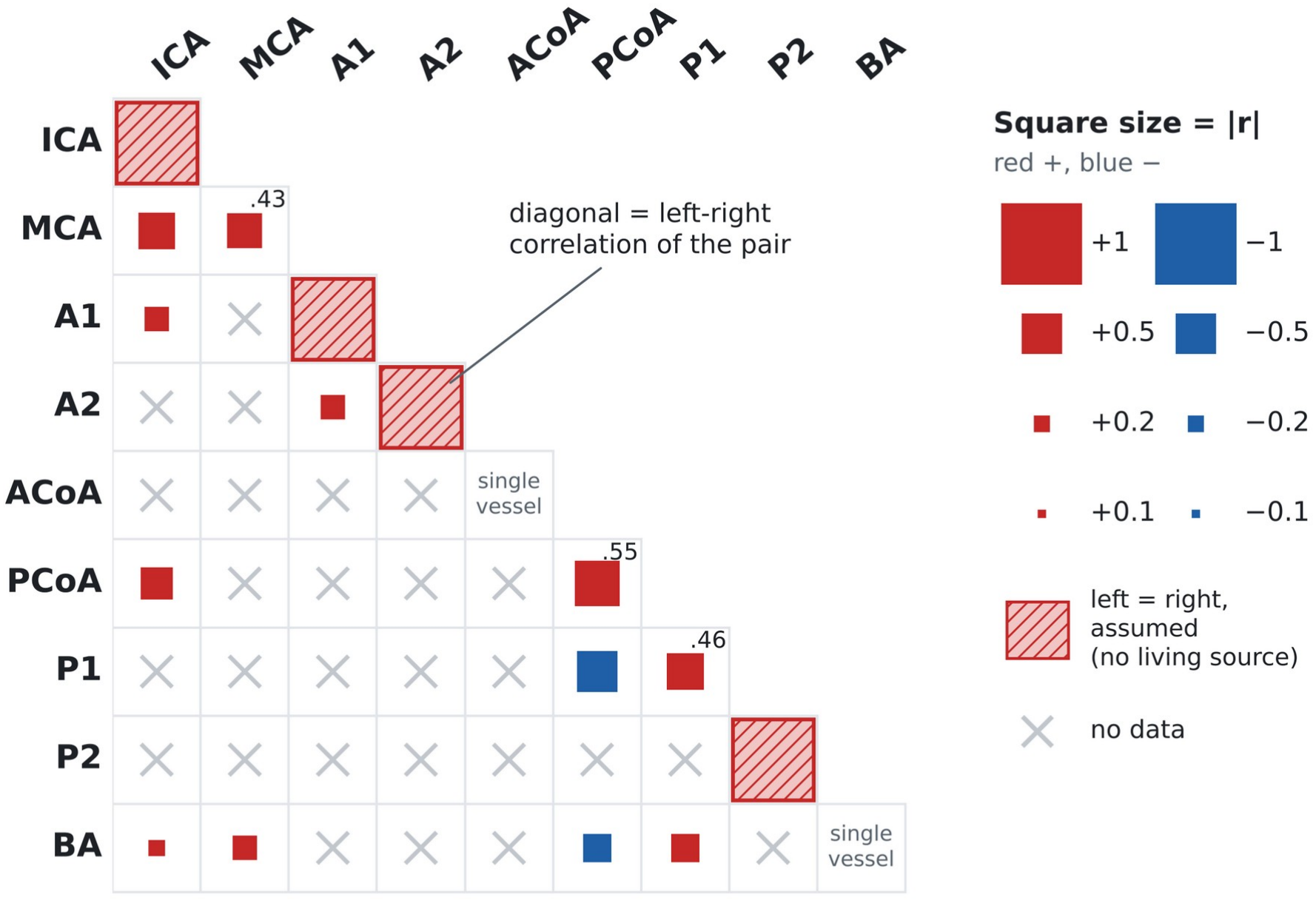
Radius correlations used in sampling (square size = |r|, red positive, blue negative). Diagonal = left–right correlation of each pair; hatched = no living source, so the two sides are made identical.

| Pair | Specified | Source | Effective, same side |
|---|---|---|---|
| BA–P1 | +0.77 | Hillen 1986, Table 3 | +0.52 |
| PCoA–P1 | −0.50 | Hillen 1986 | −0.50 |
| ICA–MCA | +0.45 | no traced source | +0.30 |
| Pair | Specified | Source | Effective, same side |
| ICA–PCoA | +0.305 | Hillen 1986, Table 3 | +0.23 |
| PCoA–BA | −0.35 | no traced source | −0.26 |
| ICA–A1 | +0.30 | no source | +0.30 |
| BA–MCA | +0.30 | no source | +0.20 |
| A1–A2 | +0.30 | no source | +0.30 |
| ICA–BA | +0.20 | no source | +0.20 |

Left–right correlations follow one rule: use a measured value where a paper gives one, otherwise make the two sides identical. Measured values: PCoA 0.554 and P1 0.457 (Conijn et al., 2009), MCA 0.43 (Omran et al., 2022; MCA length 0.23). ICA, A1, A2 and P2 are identical on both sides (Omran’s non-significant A1 value of 0.05 was not used).

For segment type s with left–right correlation ρₛ, each side’s normal is built from a shared draw G and a side-specific draw E, both N(0, R₉):

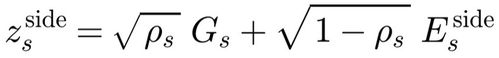

This gives exactly ρₛ between sides and is a valid correlation matrix by construction. Same-side correlations between segments with unequal ρ fall below the specified value, which is why the effective column differs. Achieved correlations were checked on 20,000 draws in every run.

### 2.5 Absent and hypoplastic communicating arteries

A PCoA or ACoA whose sampled diameter is below 0.1 mm is absent in that anatomy (infinite resistance, no flow). Below 0.8 mm it is labelled hypoplastic but kept in the circuit, matching the threshold of Krabbe-Hartkamp et al. (1998). The 0.1 mm absence cut-off is a modelling choice; for the ACoA, results were unchanged with cut-offs up to 0.8 mm diameter (Table S6).

### 2.6 Resistances and boundary conditions

Each segment has Poiseuille resistance R = 8μL/(πr⁴) with μ = 0.03 P. Afferent resistances are 1,193 dyn·s·cm⁻⁵ for each ICA and 1,653 for the BA; the peripheral MCA resistance is 4.0 × 10⁴ (Hillen et al., 1988). Peripheral A2 and P2 resistances were fitted per dataset on the complete circle to mean flows of 82 and 54 mL/min: Maaly 73,702 and 112,750, Shatri 73,994 and 112,884 dyn·s·cm⁻⁵. A common inlet pressure has a mean drawn per anatomy from N(92, 12.44²) mmHg; venous pressure is 10 mmHg; constant sinks of 29 mL/min at each ICA terminus and 37 mL/min at the basilar tip stand for small branches not in the network.

### 2.7 Pulse and wall compliance

#### Pulse

The inlet pressure is P₀q(t), with q(t) the archetypal ICA waveform of Ford et al. (2005, Table 2; 14 landmarks, PCHIP interpolation at 100 steps, T = 1 s, rescaled to unit mean; peak/mean 1.651, min/mean 0.676). The same shape drives all three inlets: separate vertebral-derived basilar pulses drove an artificial PCoA swing of 76–174 mL/min, against 3.1–4.4 mL/min with the shared shape. Ford’s waveform is a flow waveform used here as a pressure shape; this is an assumption. (Figure 5)

**Figure 5.**
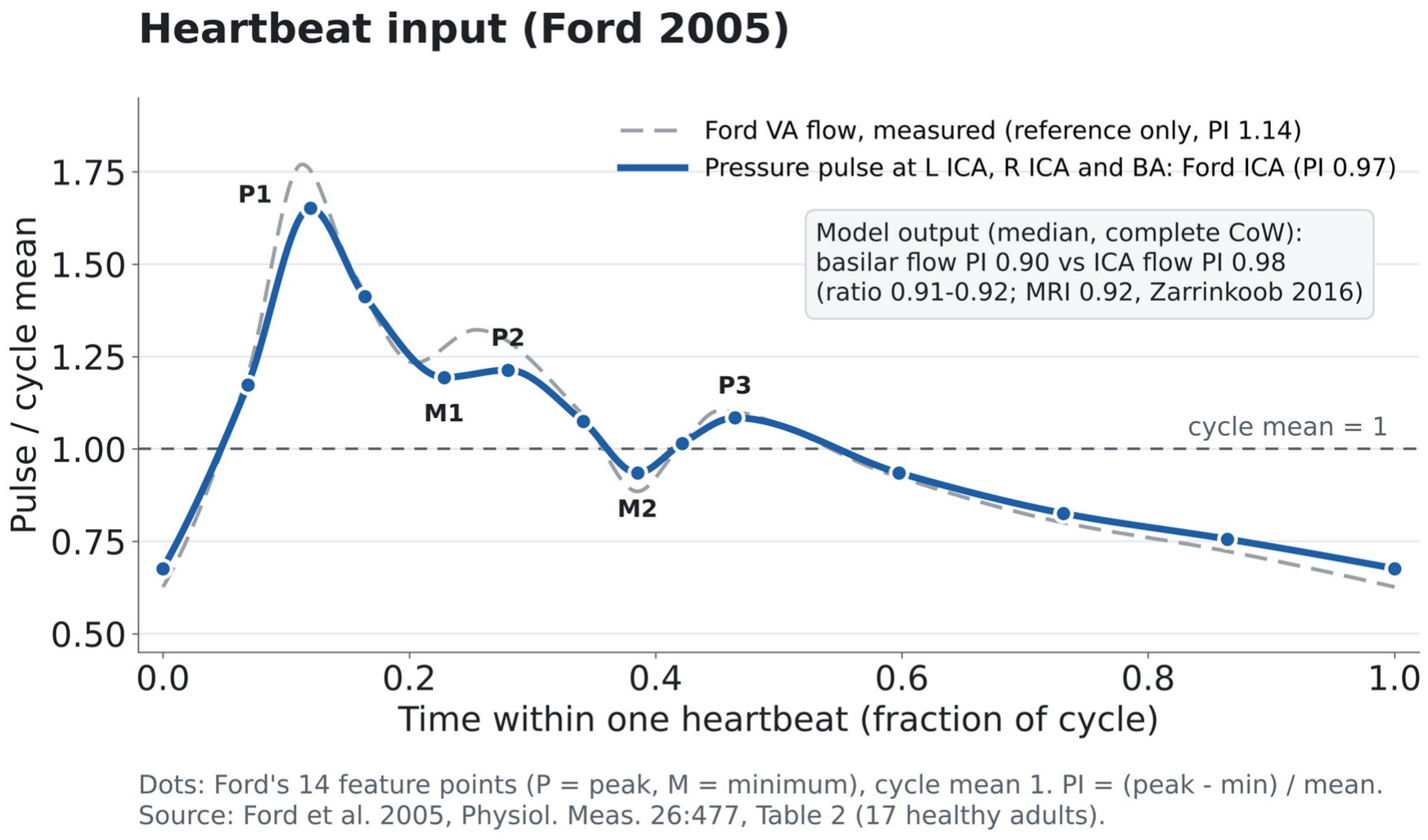
The inlet pressure pulse: Ford et al. (2005) ICA archetype, 14 feature points, cycle mean 1, used at both ICAs and the BA. Dashed: Ford’s vertebral flow waveform, shown for reference only.

#### Compliance

Each segment’s compliance is that of a thin-walled elastic tube, Cₖ = 3πr³L/(2Eh) with h = 0.25r and E = 1.6 MPa (Alastruey et al., 2007). It is lumped onto the 7 junction nodes so that every segment is counted exactly once: the seven segments joining two junctions (both PCoAs, A1s, P1s and the ACoA) give half to each end, and the nine with one junction (ICAs, MCAs, A2s, P2s, BA) give all of it to that node. Absent segments store nothing.

### 2.8 Solving the periodic steady state

Node pressures V obey **C** dV/dt + **G**V = **b**(t), with **C** the nodal capacitances, **G** the conductance matrix and **b**(t) the inlet, venous and sink terms. The cycle is split into 100 steps and integrated by backward Euler, which is unconditionally stable. Rather than integrating many cycles from rest, we solve for the periodic state directly: writing one step as Vₙ = ΦVₙ₋₁ + cₙ and requiring the end of the cycle to equal its start gives

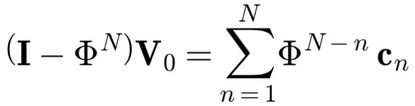

Segment flows follow from Ohm’s law at every step; mean, peak and diastolic flow are the average, maximum and minimum over the cycle. Because the circuit is linear and the drive has unit mean, the cycle-mean flow equals the steady solution exactly for any compliance. So screening and mean-flow overload are unaffected by the pulse; the pulse changes only peak quantities.

### 2.9 Variants

Six stages are run as one chain: complete circle (A); right P1 absent (B); right A1 absent (C); right PCoA absent (D); ACoA absent (E); right P1 and ACoA absent (F). Each stage removes only its own segment(s) and restores the earlier removals, so in D, E and F the right A1 is present. Each stage is evaluated on the survivors of the stage before it: B on the survivors of A, C on those of B, and D, E and F each on the survivors of C. Survivor counts therefore fall along the chain (for example, Maaly D keeps 632,123 of C’s 694,693). (Figure 6)

**Figure 6.**
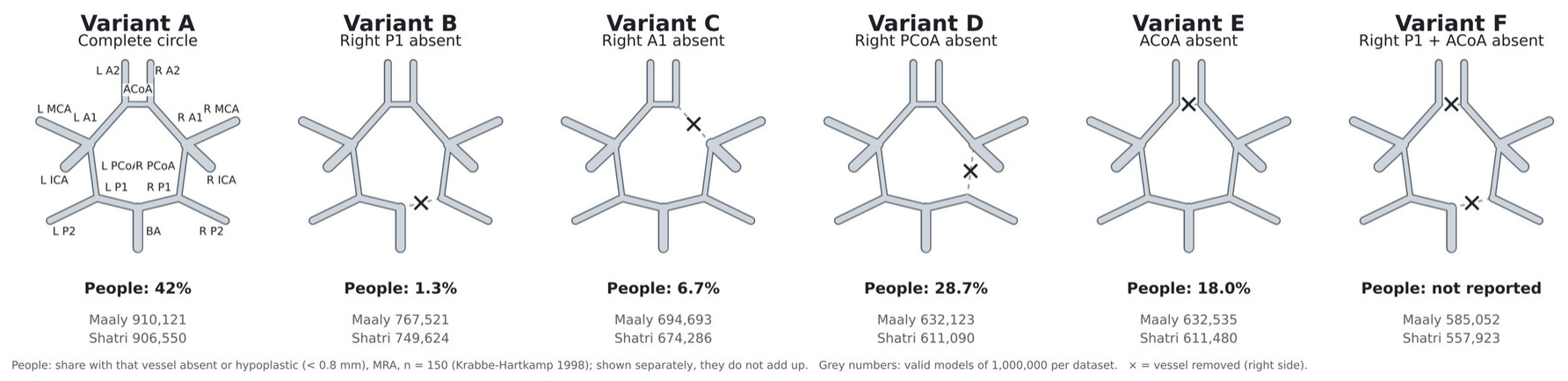
The six variants. × marks the removed segment. ‘People’ = share of people with that vessel absent or hypoplastic in an MRA study of 150 adults (Krabbe-Hartkamp et al., 1998); grey numbers = survivors of 1,000,000 per dataset.

**Figure 7.**
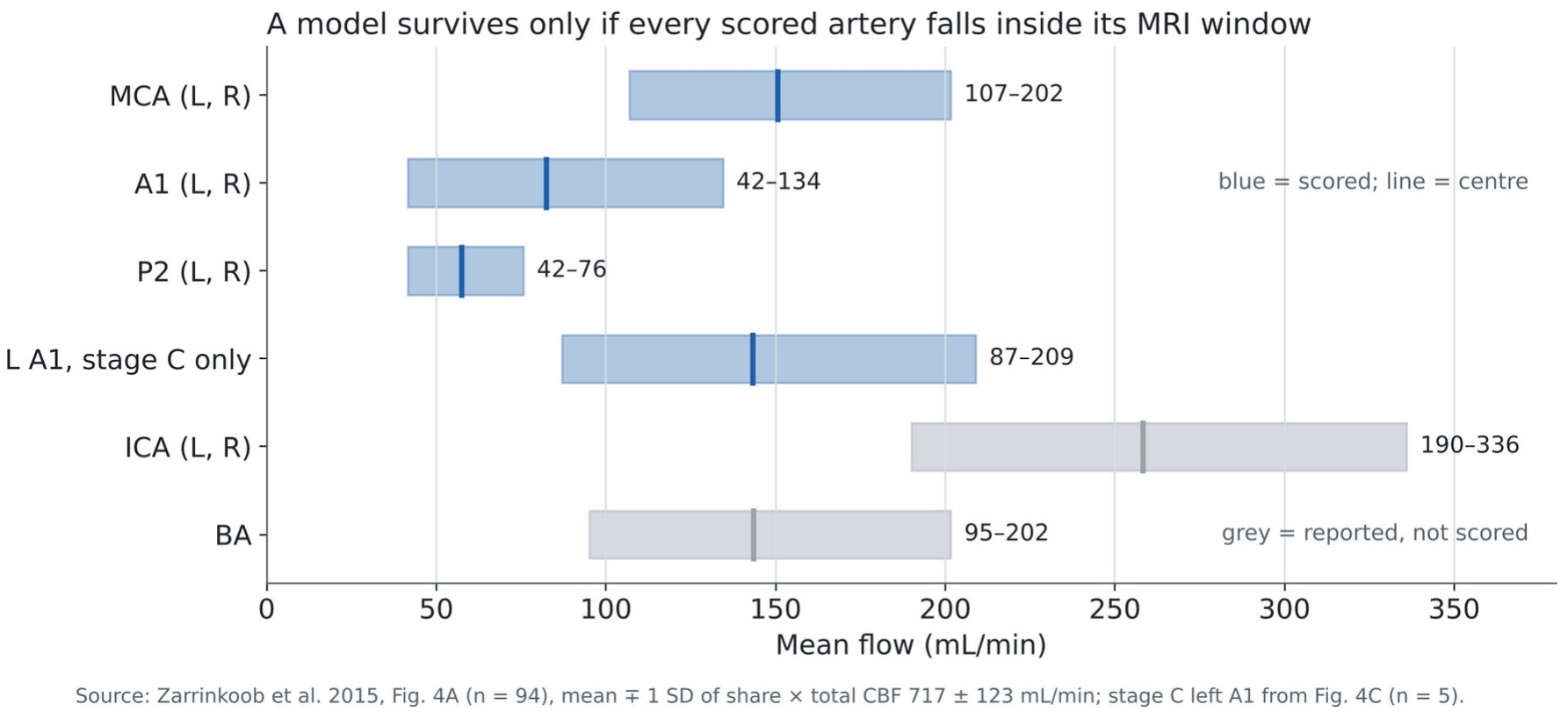
MRI acceptance windows. Blue windows are scored (a model fails if any scored flow falls outside); grey are reported only.

### 2.10 Screening against MRI

A model survives a stage only if mean flow in both MCAs, A1s and P2s lies inside a window from phase-contrast MRI in 94 healthy adults (Zarrinkoob et al., 2015). Each window is a share of total cerebral blood flow: lower bound share × (717 − 123), centre share × 717, upper bound share × (717 + 123) mL/min, where 717 ± 123 pools Zarrinkoob’s young and elderly groups. Shares are means ∓ 1 SD from Fig. 4A, taking the wider of left and right.

| Artery | Share (low / centre / high) | Window (mL/min) | Role |
|---|---|---|---|
| MCA | 0.18 / 0.21 / 0.24 | 106.92–201.60 | scored |
| A1 | 0.07 / 0.115 / 0.16 | 41.58–134.40 | scored |
| P2 | 0.07 / 0.08 / 0.09 | 41.58–75.60 | scored |
| Left A1, stage C | 0.13 / 0.19 / 0.25 (Fig. 4C) | 87–209 | scored |
| Artery | Share (low / centre / high) | Window (mL/min) | Role |
| ICA | 0.32 / 0.36 / 0.40 | 190.08–336.00 | reported |
| BA | 0.16 / 0.20 / 0.24 | 95.04–201.60 | reported |

The ICA and BA include branches the model holds only as sinks, so they are reported, not scored. A removed segment is never scored, and a scored flow at or below 0.1 mL/min counts as a failure.

### 2.11 Outputs

#### Overload

Within each surviving model, |Qₖ| = a rₖ⁴ + b is fitted by least squares over the 15 non-basilar segments that carry flow; load is |Qₖ| divided by the fitted value. A segment is overloaded above 2× (main threshold), with 3× and 4× also reported. Communicating arteries are fitted but not ranked.

Shares use each stage’s survivors as denominator. Overload on peak flow is reported as a check.

#### Peak wall shear stress and Reynolds number

With Qₚₖ = max(|Q_peak|, |Q_diastolic|), τ = 4μQₚₖ/(πr³) and Re = 2ρQₚₖ/(πμr), with ρ = 1.06 g/cm³. Shear is reported as median and 95th percentile per artery (Pa); Re as the share of models above 1,400, 1,800, 2,300 and 4,000.

#### Pulsatility

PI = (Q_peak − Q_diastolic)/Q_mean, averaged over left and right within a model, then the median over models.

#### Check against MRI (not used for screening)

Modelled right-to-left ICA flow ratio, basilar-to-ICA PI ratio and mean BA flow are compared with Zarrinkoob et al. (2015, 2016).

### 2.12 Main run and ablations

Each run used 1,000,000 anatomies per dataset and seed 1. The main run is pulsatile and correlated; three ablations remove the pulse, the correlations, or both. Because mean flow does not depend on the pulse, runs with the same sampling have identical survivors and mean flows; differences in peak quantities are due to the pulse alone.

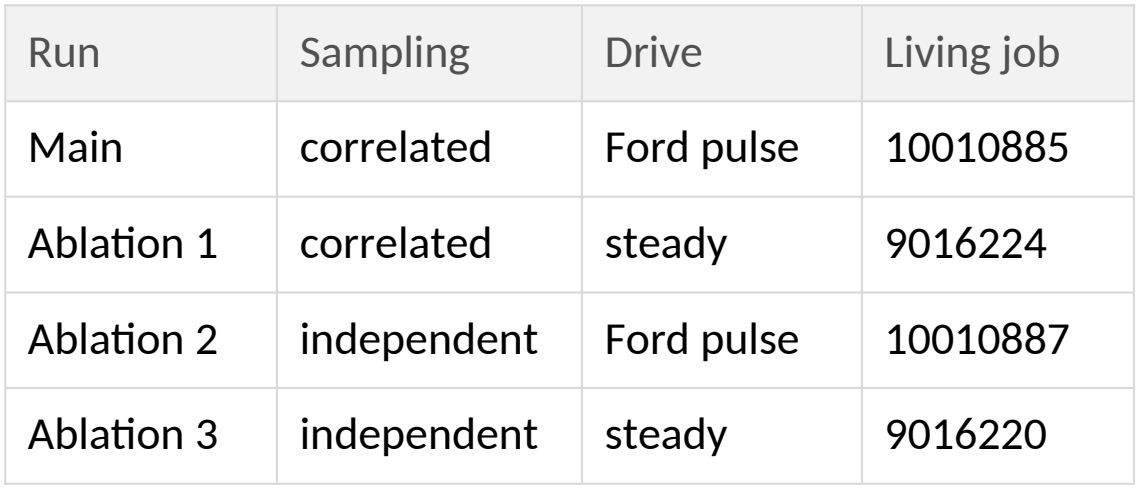

| Run | Sampling | Drive | Living job |
|---|---|---|---|
| Main | correlated | Ford pulse | 10010885 |
| Ablation 1 | correlated | steady | 9016224 |
| Ablation 2 | independent | Ford pulse | 10010887 |
| Ablation 3 | independent | steady | 9016220 |

### 2.13 Verification

An independent Python solver matched the MATLAB solver to a relative 7.6 × 10⁻¹¹ or better in mean, peak and diastolic flow, and absent segments carried exactly zero flow. Backward Euler at 100 steps differed from an exact frequency-domain solution by 0.27% (typical) and 1.09% (largest) in peak flow. The pulsatile and steady solutions of the same anatomies gave identical survivors and mean flows (relative difference at most 2.1 × 10⁻⁸). Moving from the earlier compliance allocation to the 50/50 rule changed peak flows by at most 0.71% and changed no leading artery or ranking.

#### Sensitivity analyses

were run on the final model, living datasets only, 1,000,000 anatomies each (Table S6): wall stiffness E = 2.8 and 13.8 MPa; random seeds 2 and 3; every left–right correlation set to 0.4, 0.65, 0.9 and 1; inlet-pressure SD 0 and 20 mmHg (main run 12.44); ACoA absence cut-off 0.01, 0.02 and 0.04 cm radius (main run 0.005). In every test the overload leader was the same artery as in the main run in all 12 dataset-by-stage cells, the stage C left A1 stayed overloaded in 72–74% (Maaly) and 85–86% (Shatri) of survivors, and the ACoA (stage C) and right PCoA (stage B) shear changed by at most 0.6 Pa. Stiffness and the ACoA cut-off left survivors and mean flows unchanged, as linearity and the living ACoA sizes require (no living ACoA is drawn below 0.04 cm); stiffness lowered the BA/ICA pulsatility ratio from 0.911 to 0.901 (2.8 MPa) and 0.894 (13.8 MPa). The artery with the highest shear in the complete circle changed only between near-tied candidates (MCA vs A1, 15–22% each) when the left–right correlation was 0.9 or 1. The inlet-pressure spread changed the number of survivors most: with no spread every sampled anatomy passed the screen, and with 20 mmHg 72% passed at stage A and 20–22% at stage F, while the overload and shear results stayed the same.

### 2.14 Implementation

MATLAB R2020b on the University of Houston Carya cluster (16 cores, 48 GB requested, at most 20.2 GiB used). Only mean, peak and diastolic flow per segment are stored. Each run records SHA-256 hashes of all code and configuration files. Shares carry 95% Wilson intervals; comparisons between arteries use 95% paired log-ratio intervals. Code availability is stated under Declarations.

## Results

### 3.1 The model reproduces measured inflow behaviour (Figures 8–10)

Without per-anatomy tuning, the sampled living anatomies give physiological flows: at the mean inlet pressure (92 mmHg) every one of them falls inside the MRI windows (Table S6). With the inlet pressure sampled, about 91% of combinations pass in the complete circle for both datasets, falling to 56–59% when the right P1 and ACoA are both absent (Table 1); the excluded combinations are those with extreme pressures, and the overload and shear results are the same with or without them (Table S6). The model was not tuned to the ICA or BA, yet the median basilar flow is 143.9 mL/min (IQR 133.2– 155.1) in the complete circle, inside Zarrinkoob’s BA window of 95–202 mL/min. The basilar-to-ICA pulsatility ratio is 0.911 in the complete circle and 0.920 with the right A1 absent, close to the 0.917 measured in healthy elderly adults (Zarrinkoob et al., 2016). With the right A1 absent, the right ICA carries 0.59 times the left ICA flow (median of ratios), because the left side now feeds both anterior territories.

**Figure 8.**
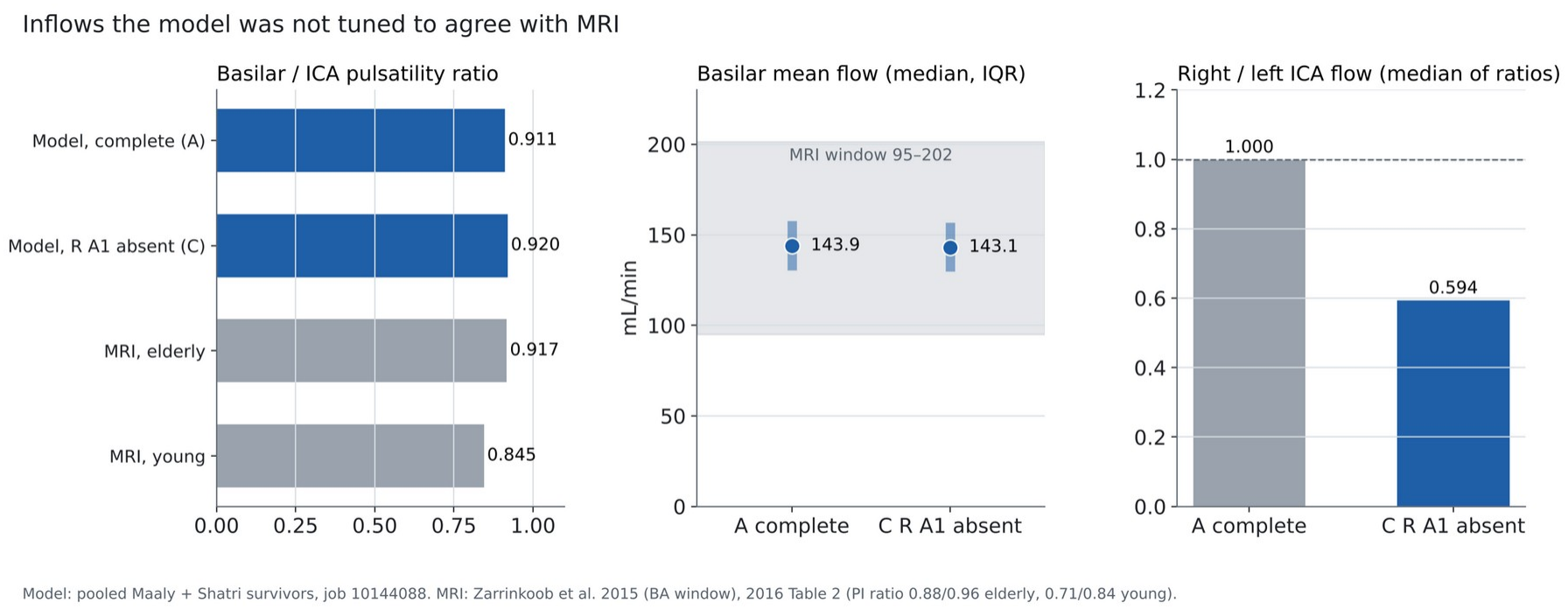
Checks against MRI that were not used for screening. Left: basilar-to-ICA pulsatility ratio, model 0.91–0.92 vs 0.92 measured in healthy elderly adults and 0.85 in young adults (Zarrinkoob et al., 2016). Middle: basilar mean flow sits in the middle of the MRI window. Right: with the right A1 missing, the right ICA carries 0.59× the left ICA flow.

**Table 1.** Survivors per stage (of 1,000,000 sampled anatomies).

| Stage | Missing | Maaly | Shatri |
|---|---|---|---|
| A | none | 910,121 | 906,550 |
| B | right P1 | 767,521 | 749,624 |
| C | right A1 | 694,693 | 674,286 |
| D | right PCoA | 632,123 | 611,090 |
| E | ACoA | 632,535 | 611,480 |
| F | right P1, ACoA | 585,052 | 557,923 |

**Figure 9.**
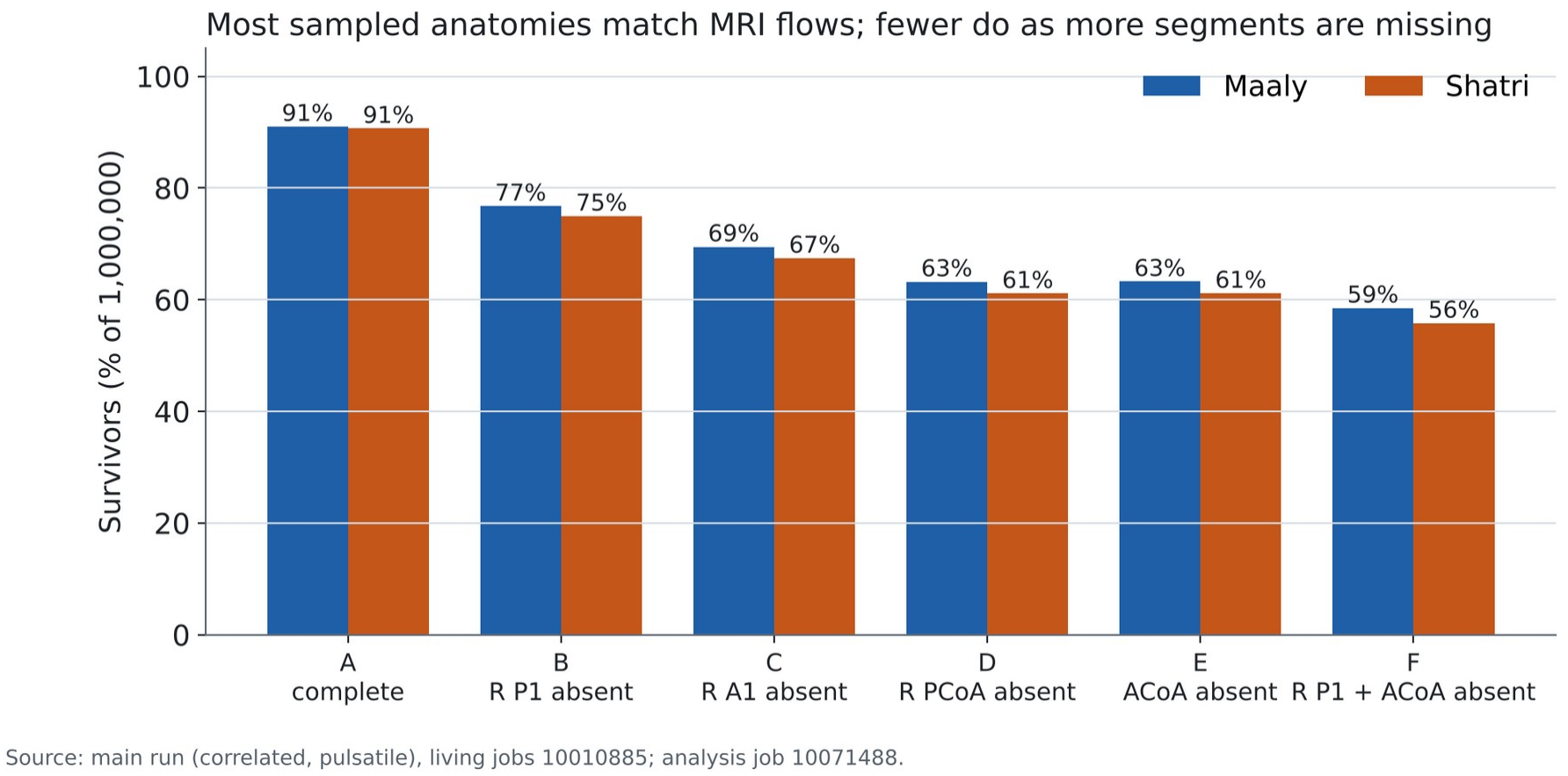
Survivors per variant as a share of the one million sampled anatomies. Because each stage is evaluated on the survivors of the stage before it, the counts fall along the chain. Values as in Table 1.

**Figure 10.**
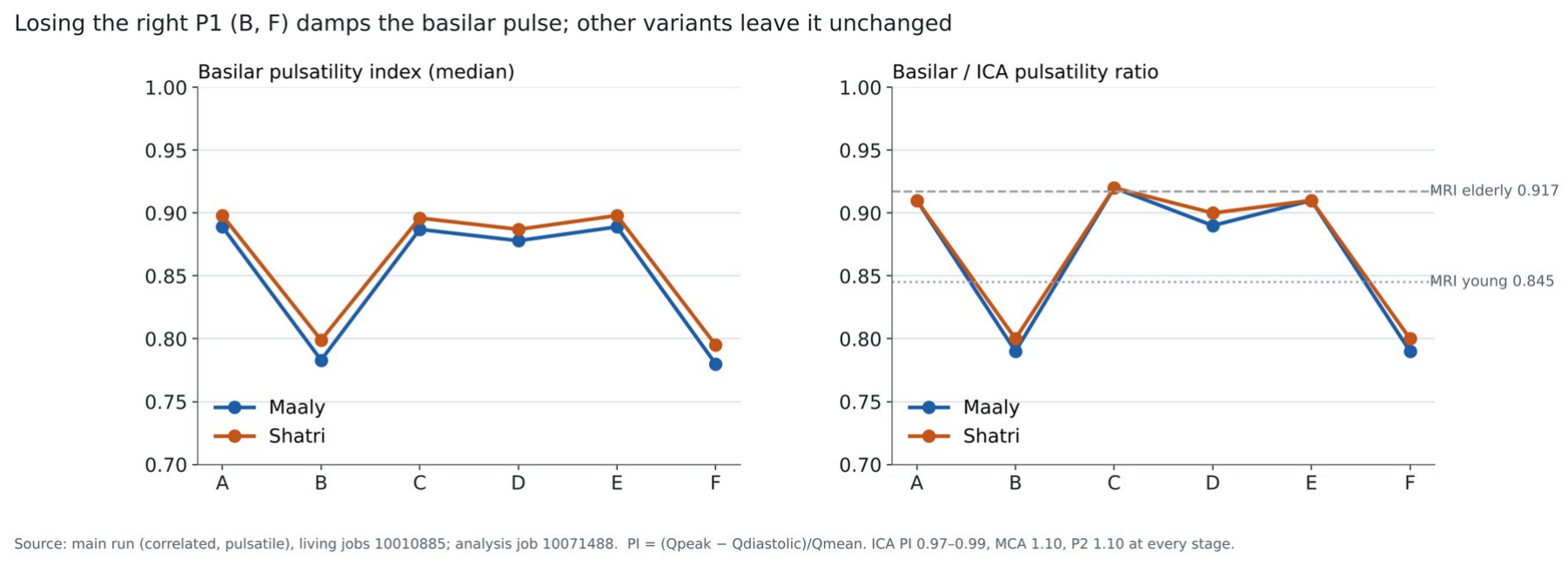
Basilar pulsatility by variant. Losing the right P1 (B, F) lowers the basilar PI from about 0.89 to 0.78–0.80; the other variants leave it close to the elderly MRI value.

### 3.2 Overload depends on anatomy, and one variant dominates (Figures 11–12)

The clearest result is the left A1 when the right A1 is missing. It carries more than twice the flow its size predicts in 74.4% of Maaly and 86.0% of Shatri survivors, the highest overload share of any artery at any stage. Above 3× the share falls to 0.02% and 0.34%, so the overload is consistent but moderate.

**Figure 11.**
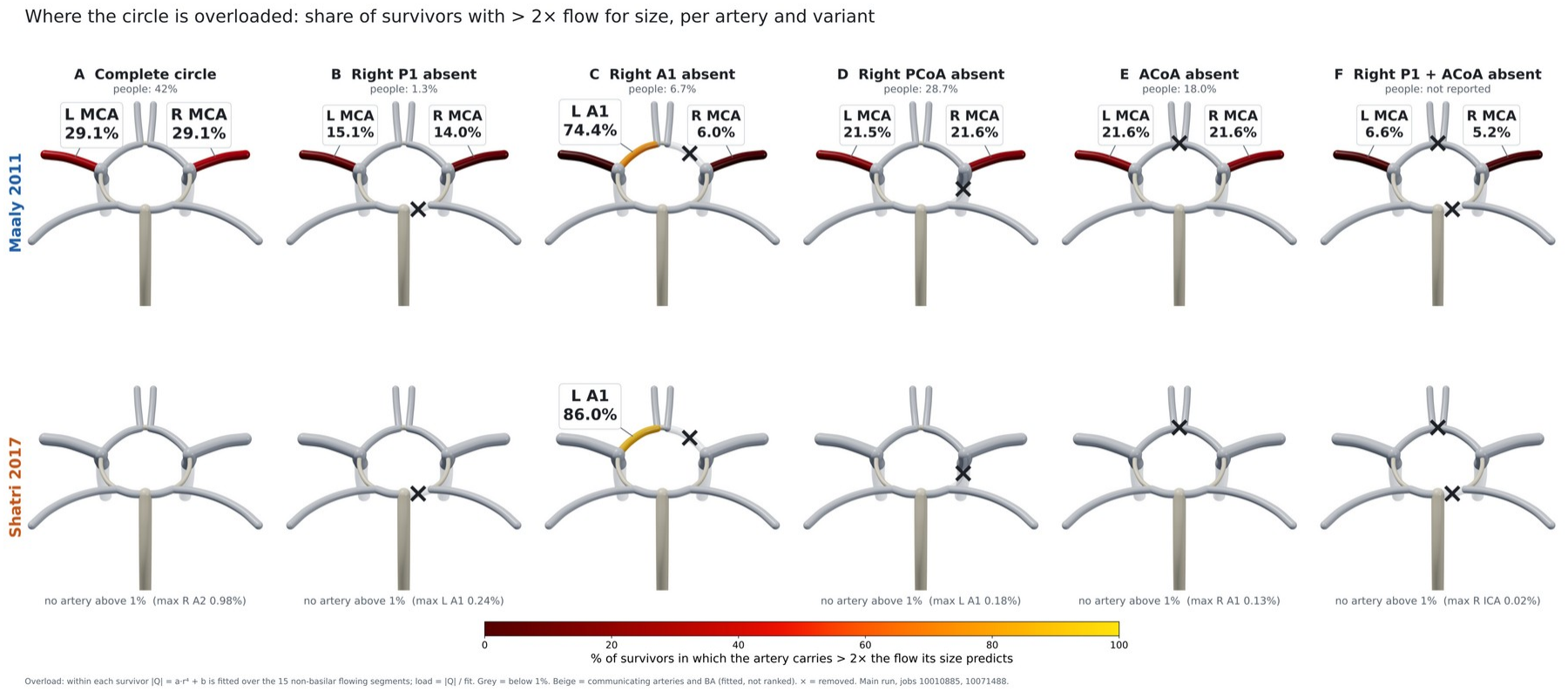
a. Where the circle is overloaded, drawn on the vessels. Each artery is drawn at its dataset-mean diameter; colour = % of survivors in which it carries more than twice the flow its size predicts (grey below 1%; beige = communicating arteries and BA, fitted but not ranked). Labels give the overloaded arteries. Only one result holds in both datasets: the left A1 when the right A1 is absent (74.4% Maaly, 86.0% Shatri).

**Figure 11.**
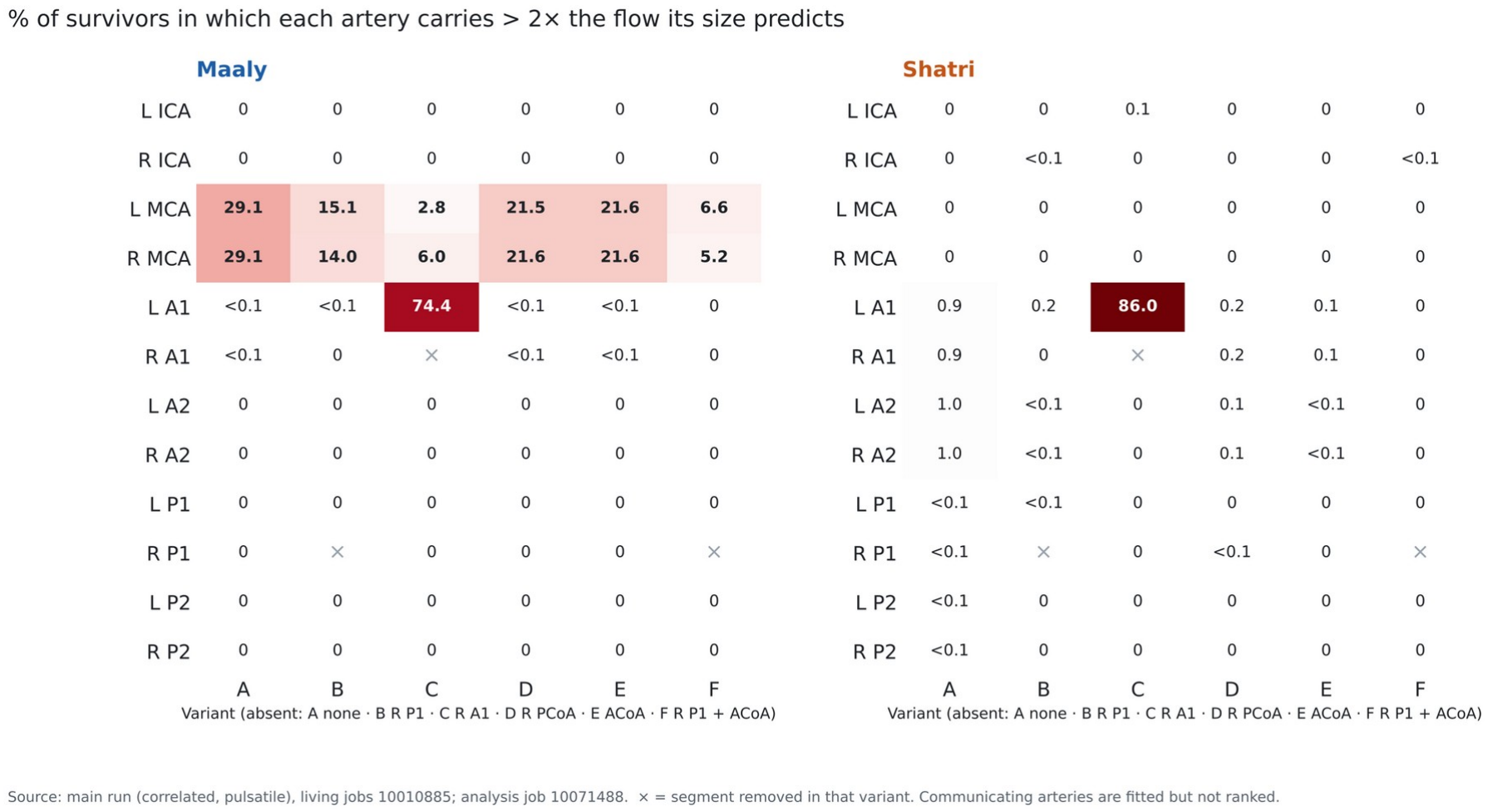
b. The same overload shares for every artery as a table-style map: % of survivors in which each artery carries more than twice the flow its size predicts, by variant (columns) and dataset. The dark cell is the left A1 with the right A1 absent. × = removed segment.

**Table 2.** Arteries overloaded (>2×) in at least 1% of survivors.

| Stage | Maaly | Shatri |
|---|---|---|
| A | R MCA 29.1%, L MCA 29.1% | none (A2 0.98%) |
| B | L MCA 15.1%, R MCA 14.0% | none |
| C | **L A1 74.4%**, R MCA 6.0%, L MCA 2.8% | **L A1 86.0%** |
| D | R/L MCA 21.5% | none |
| E | R/L MCA 21.6% | none |
| F | L MCA 6.6%, R MCA 5.2% | none |

**Figure 12.**
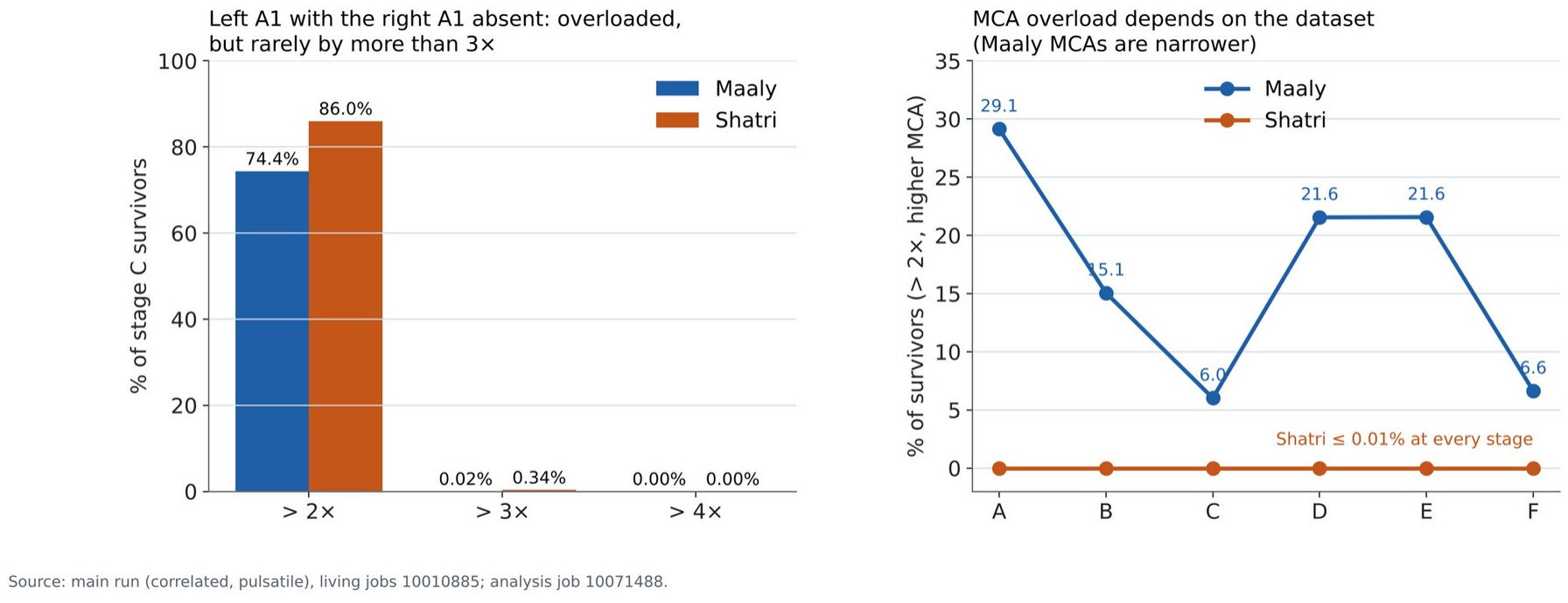
Left: the stage C left A1 overload at 2×, 3× and 4×; it is consistent but moderate. Right: MCA overload by variant; present in Maaly, absent in Shatri.

Outside stage C, the two datasets differ. In Maaly both MCAs are overloaded in about 29% of complete-circle survivors (21.5% at D and E, 14–15% at B, 5–7% at F). In Shatri no MCA is overloaded in more than 0.01% of survivors at any stage, and no artery other than the stage C left A1 exceeds 1%. The difference follows the input data: Maaly’s MCAs are narrower (mean 2.50 vs 3.35 mm) while both datasets must deliver the same measured MCA flow, so a Maaly MCA carries more flow than its size predicts. Overload is therefore a property of the measured anatomy, not a fixed feature of the circle.

### 3.3 Peak wall shear stress moves to the communicating arteries when a segment is missing (Figures 13–14)

In the complete circle peak shear is spread across the main arteries: the artery with the highest shear varies from model to model, and no single artery leads in more than 22% of models. Typical peak shear is 8–10 Pa in the A1, A2 and MCA (medians; Maaly MCA 8.8 Pa, Shatri MCA 3.7 Pa).

**Figure 13a.**
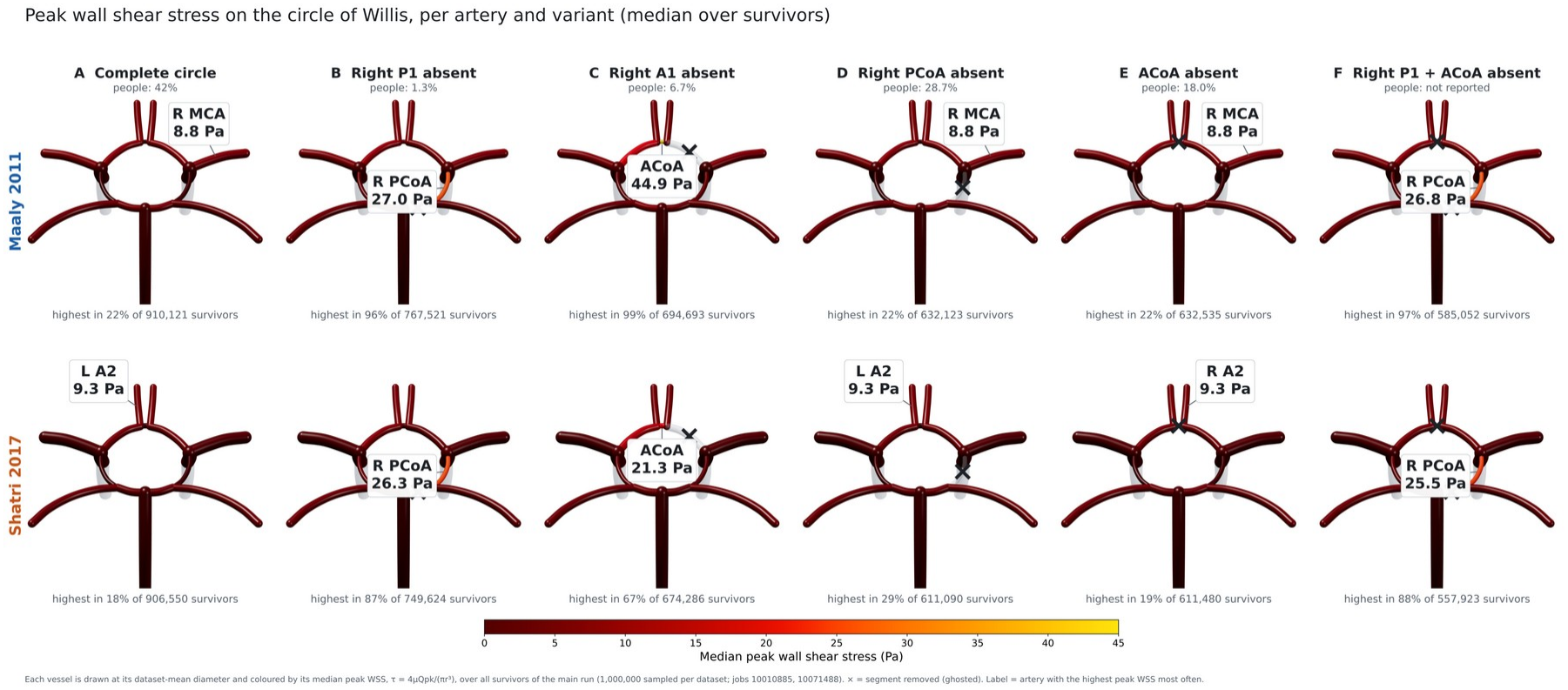
Peak wall shear stress drawn on the vessels (median over survivors; red–yellow scale as Figure 11a). In the complete circle no artery stands out; when a segment is missing, the vessel that takes over its supply turns orange-yellow: the right PCoA in B and F (26–27 Pa, highest in 87–97% of survivors) and the ACoA in C (44.9 Pa Maaly, 21.3 Pa Shatri).

**Figure 13b.**
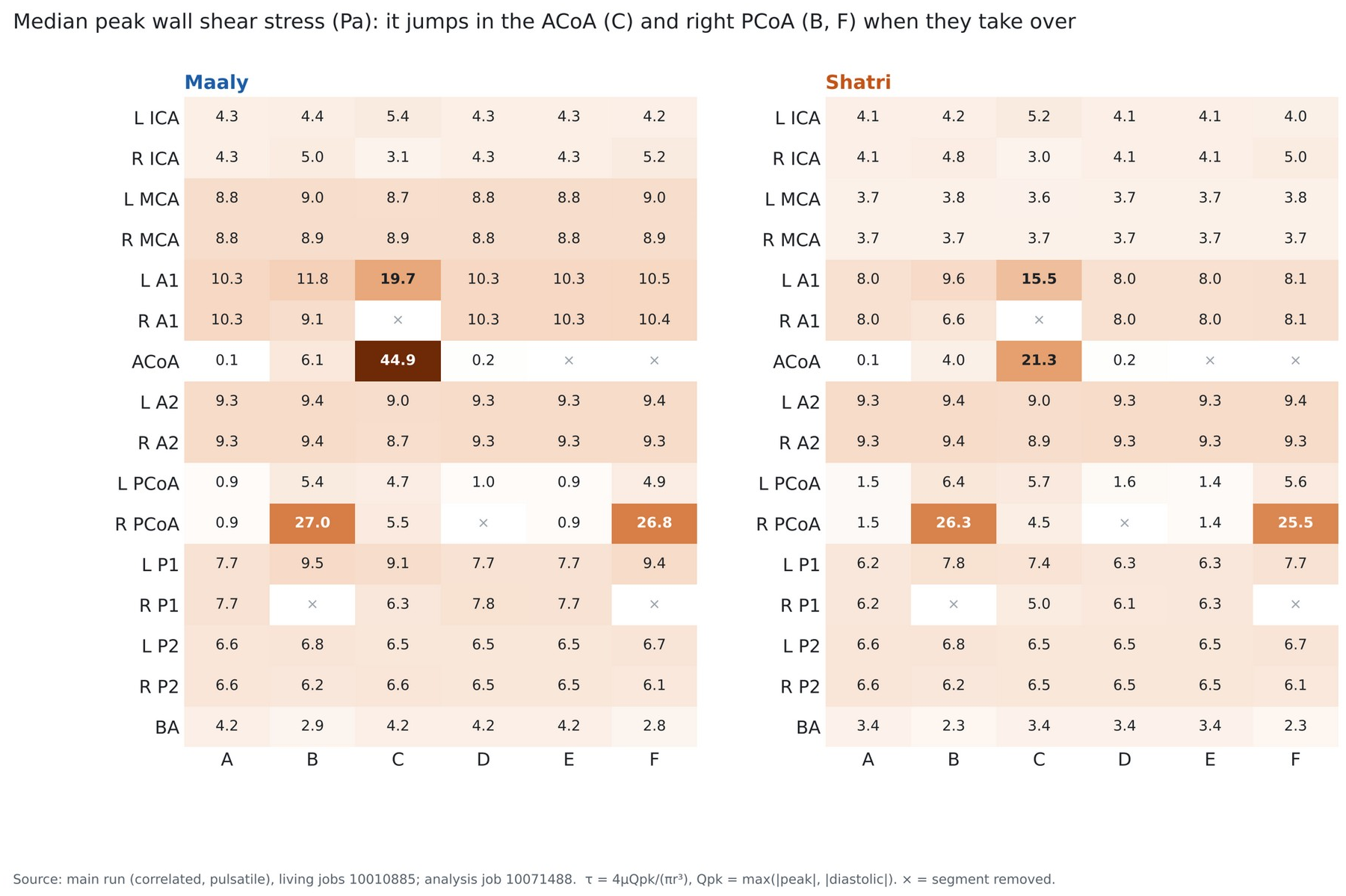
Median peak wall shear stress (Pa) for every artery and variant, as numbers. Shear rises sharply in the ACoA when the right A1 is missing (C) and in the right PCoA when the right P1 is missing (B, F).

**Table 3.**
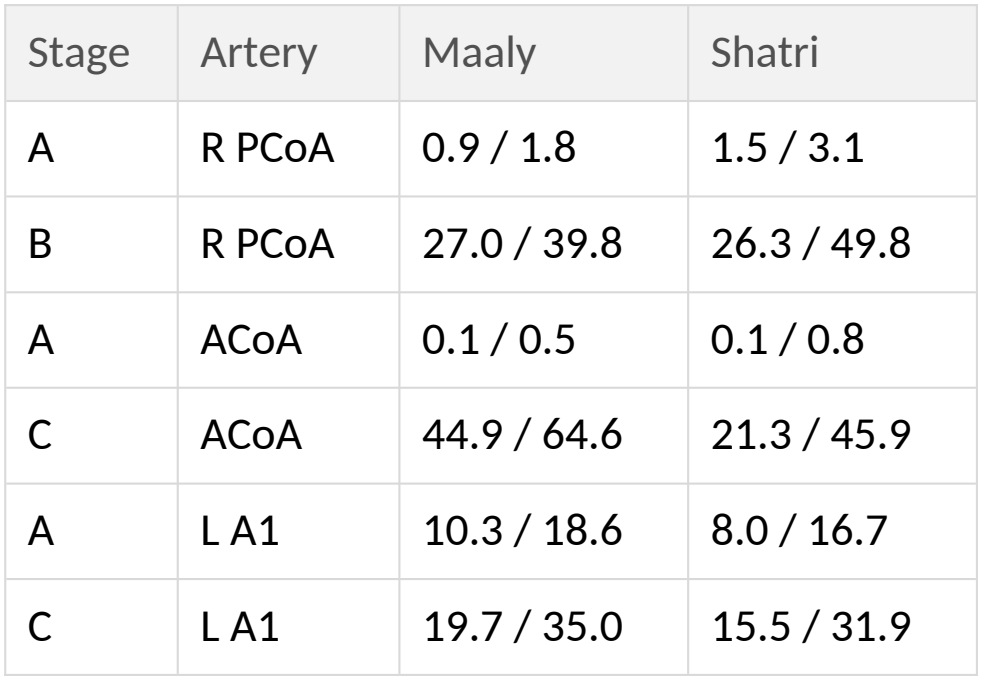
Median / 95th percentile peak wall shear stress (Pa) in the artery that takes over the flow.

| Stage | Artery | Maaly | Shatri |
|---|---|---|---|
| A | R PCoA | 0.9 / 1.8 | 1.5 / 3.1 |
| B | R PCoA | 27.0 / 39.8 | 26.3 / 49.8 |
| A | ACoA | 0.1 / 0.5 | 0.1 / 0.8 |
| C | ACoA | 44.9 / 64.6 | 21.3 / 45.9 |
| A | L A1 | 10.3 / 18.6 | 8.0 / 16.7 |
| C | L A1 | 19.7 / 35.0 | 15.5 / 31.9 |

**Figure 14a.**
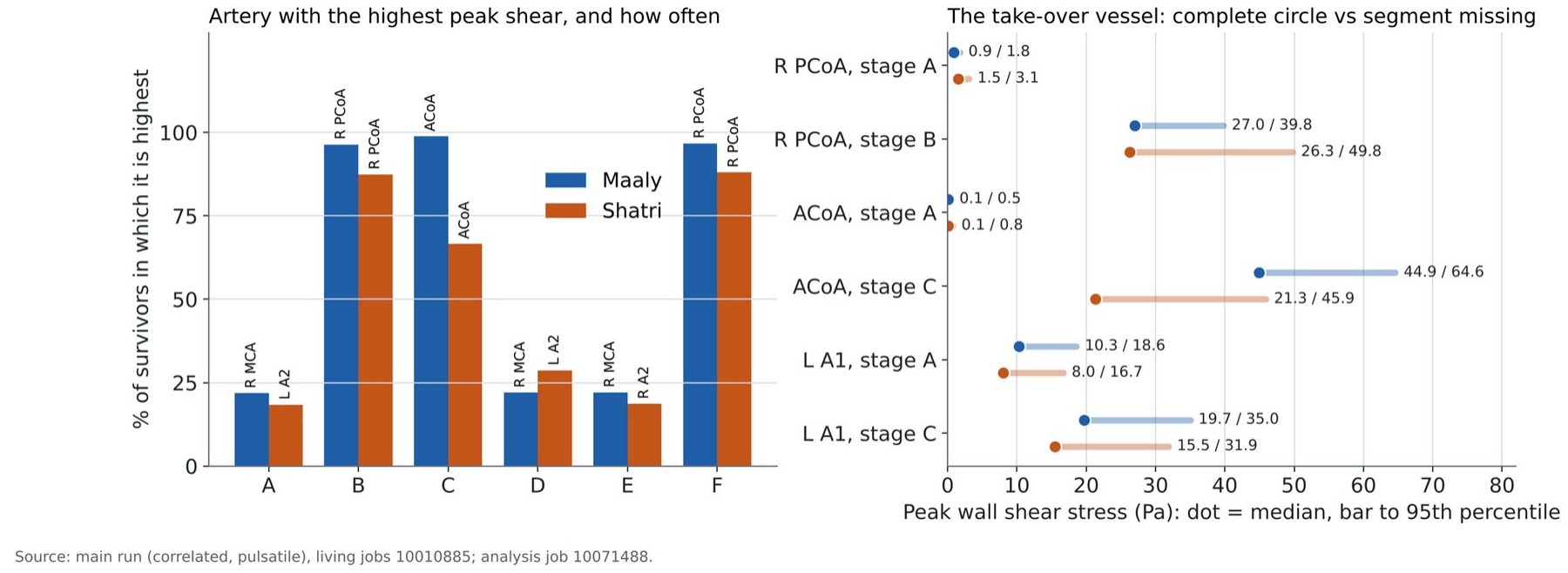
Left: the artery with the highest peak shear in each variant and how often it leads. Right: median and 95th percentile shear in the take-over vessel, complete circle vs segment missing.

**Figure 14b.**
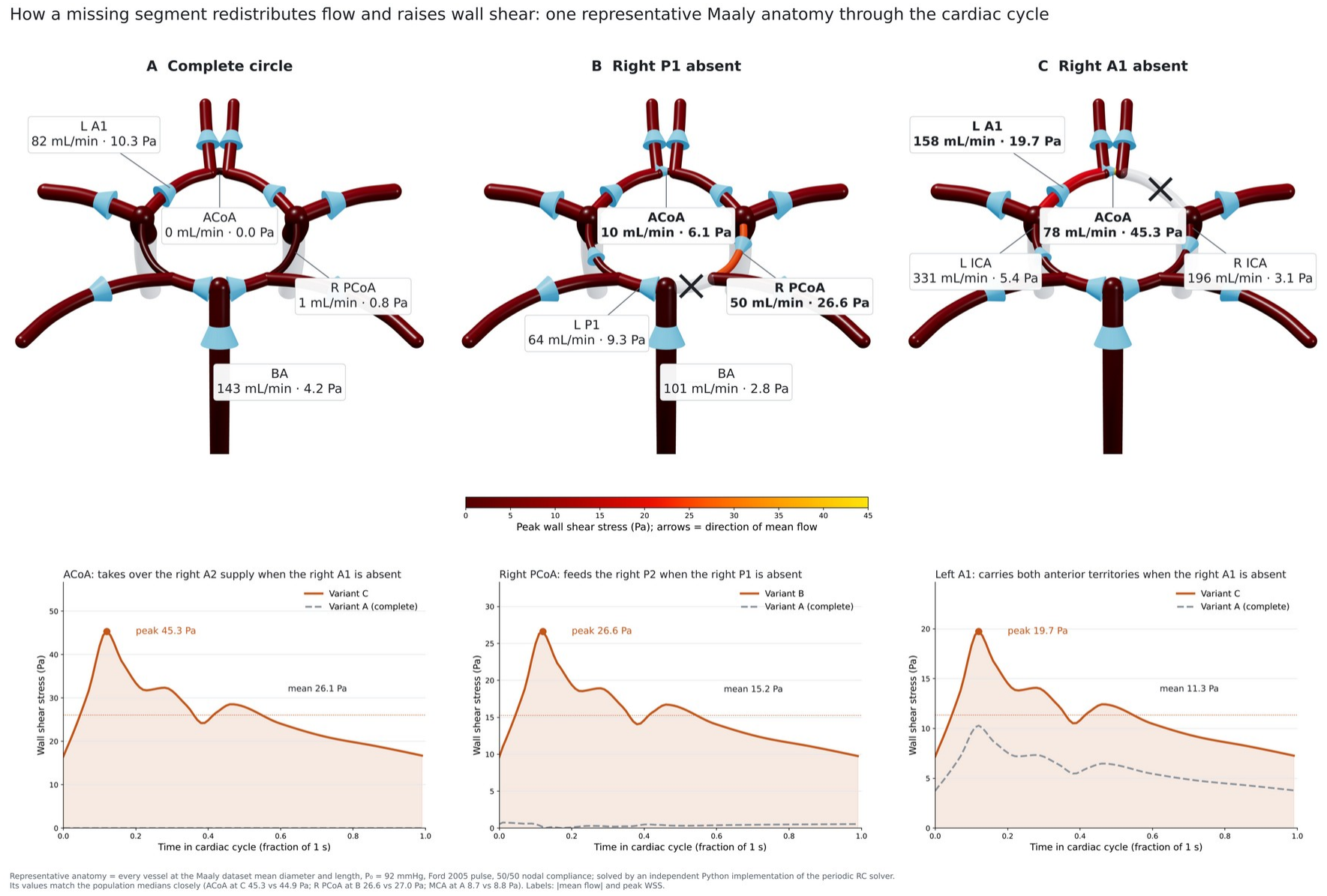
Computing the shear in the take-over arteries through one heartbeat. One representative Maaly anatomy (every vessel at the dataset mean) solved in variants A, B and C. Top: vessels coloured by peak wall shear, blue cones = direction of mean flow, labels = mean flow and peak shear. Bottom: wall shear stress over the cardiac cycle, τ(t) = 4μQ(t)/(πr³), in the ACoA, right PCoA and left A1 (orange) against the complete circle (grey dashed). The ACoA goes from no flow to 78 mL/min and a 45 Pa systolic peak; the right PCoA from 1 to 50 mL/min and 27 Pa. These single-anatomy values agree with the population medians to within 0.4 Pa.

Removing a segment concentrates shear in the communicating artery that takes over its flow. With the right P1 absent (B, F), the right PCoA has the highest shear in 96–97% of Maaly and 87–88% of Shatri models, with median 26–27 Pa against about 1 Pa when the P1 is present. With the right A1 absent (C), the ACoA has the highest shear in 98.8% of Maaly and 66.6% of Shatri models (median 44.9 and 21.3 Pa, 95th percentile 64.6 and 45.9 Pa); in the remaining Shatri models the left A1 leads. These are the same segments where aneurysms are clinically common: A1 asymmetry is linked to ACoA aneurysms (Lee et al., 2025), and in patient-specific CFD a fetal-type PCoA raises wall shear in PCoA aneurysms (Schwab et al., 2025).

### 3.4 Flow stays laminar (Figure 15)

The highest peak Reynolds number in any living survivor is 1,814 (Shatri, left A1, stage C); no model exceeds 2,300. So the laminar Poiseuille assumption holds for the living anatomies even at peak systole.

**Figure 15.**
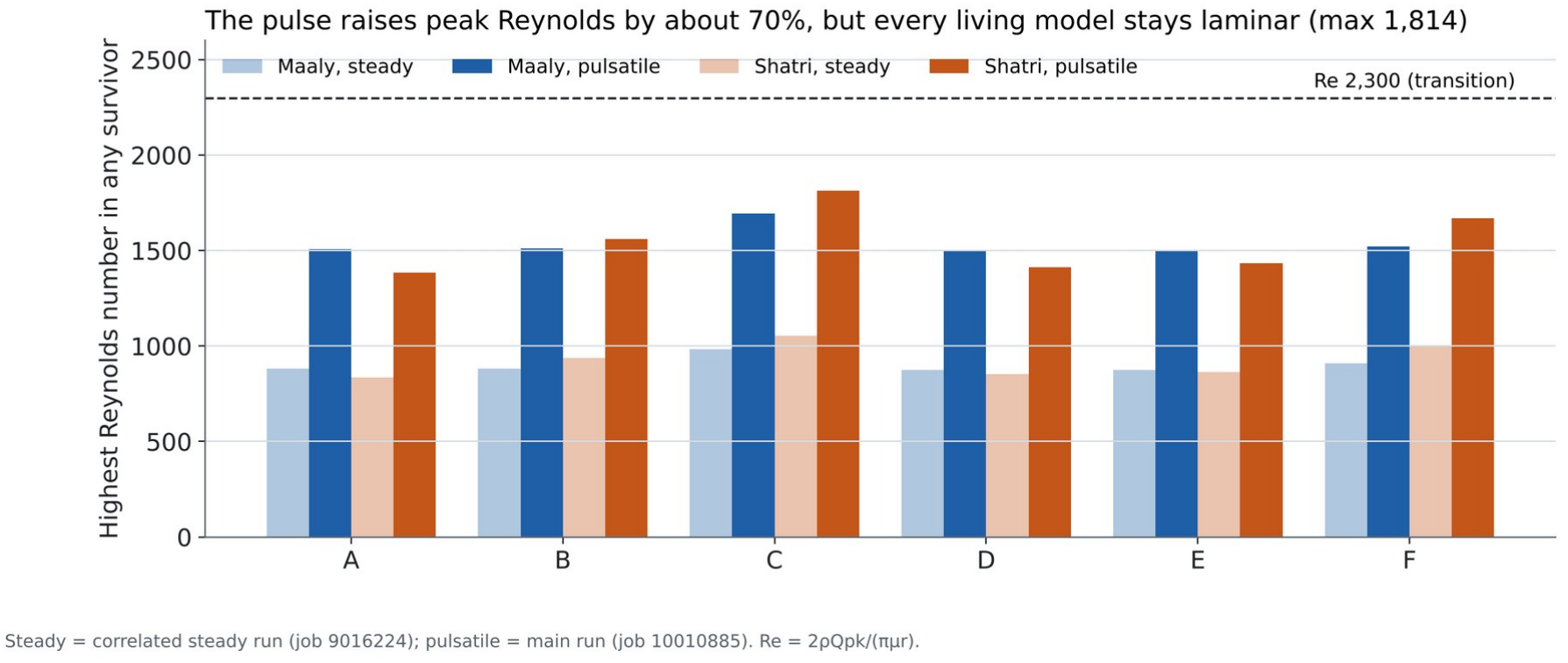
Highest Reynolds number in any survivor, steady vs pulsatile, by variant. The pulse raises the maximum by about 70% but no living model reaches 2,300.

### 3.5 What the pulse and the correlations add (Figure 16)

The pulse does not change who survives or the mean-flow overload; it changes only peak quantities. It raises the highest Reynolds number from 836–1,068 (steady) to 1,385–1,839 (pulsatile) across the living stages. Peak-flow overload tracks mean-flow overload closely (stage C left A1: 77.6% vs 74.4% in Maaly, 88.2% vs 86.0% in Shatri).

**Figure 16.**
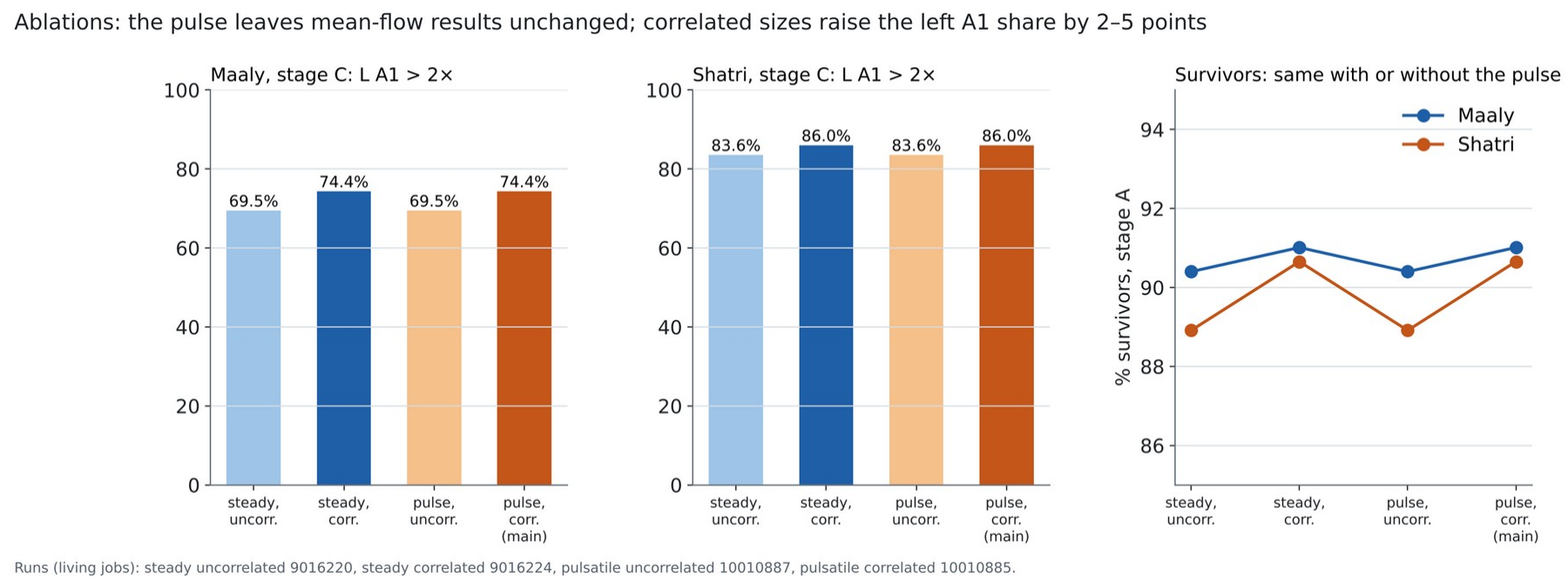
Ablations. Left and middle: left A1 overload at stage C in the four runs; the pulse does not change it, correlated sizes raise it. Right: survivors in the complete circle are the same with or without the pulse.

Correlated sampling changes the population. It raises survivors slightly (Maaly stage A 904,002 → 910,121) and raises the stage C left A1 overload from 69.5% to 74.4% (Maaly) and 83.6% to 86.0% (Shatri). Every artery overloaded in at least 1% of survivors is the same with or without correlations; leaders below 1% sometimes swap (for example Shatri stage B). In the uncorrelated Shatri run, left ICA overload at stage C is 2.2%; with correlations it falls to 0.15%. The ICA–MCA and ICA–A1 correlations used here have no traced source.

## Discussion

### Main finding

Across two living MRA datasets and six variants, two kinds of result appear. One depends on the dataset: Maaly’s narrower MCAs lead overload in five of six variants (7–29% of survivors), while Shatri’s are not. The other holds in both datasets: when a segment is missing, overload and high shear land on predictable vessels: the remaining A1 when one A1 is absent, and the ACoA or PCoA when it takes over a missing segment’s flow. The overload is moderate (rarely above 3×) but consistent (74–86% of survivors).

### Link to aneurysm sites

The vessels the model flags are the ones where aneurysms are common. A1 asymmetry and aplasia are far more frequent in patients with ACoA aneurysms (Lee et al., 2025), and our model puts the highest shear at the ACoA in 67–99% of survivors with one A1 missing. High wall shear with a positive gradient is the condition associated with aneurysm initiation (Meng et al., 2014). The model does not predict aneurysms; it shows which variants put which vessels under the haemodynamic conditions linked to them, and how often.

### Overload depends on the anatomy data

The two datasets agree on the stage C result but disagree on the MCA. Because Maaly’s MCAs are narrower than Shatri’s while both must carry the same measured flow, Maaly’s MCAs appear overloaded in up to 29% of models. Population results therefore depend on the source of the anatomy, and a study that uses one standard anatomy cannot see this.

### Why a circuit model

A circuit is cheap enough to solve a million anatomies per variant, and its results can be traced to the network: the overloaded A1 and the high-shear ACoA follow directly from flow redistribution around a ring with one branch removed, as Hillen et al. (1988) showed with the Wheatstone-bridge analogy. The pulsatile, correlated model keeps that transparency. The pulse adds peak quantities but leaves mean flows unchanged, and correlated sampling shifts the overload shares by 2–5 percentage points without changing which arteries are flagged.

### Limitations

- Lumped model: no branching losses, no 3D flow features, no local shear patterns; shear is the Poiseuille wall value.
- Cerebral autoregulation is not modelled; peripheral resistances are fixed per dataset.
- Six of the nine vessel-to-vessel correlations have no traced source, including ICA–MCA and ICA–A1.
- One pulse shape drives all three inlets; Ford’s flow waveform is used as a pressure shape.
- Screening windows come from one MRI study (Zarrinkoob et al., 2015); the stage C left A1 window rests on five subjects.
- The 0.1 mm absence cut-off has no published source.
- The MRI screen mainly constrains the inlet pressure, not the anatomy: with the inlet pressure fixed at 92 mmHg every sampled living anatomy produced flows inside the windows, so anatomies are rejected in the main run only in combination with a sampled pressure far from the mean. The overload and shear results do not depend on this (Table S6). This is partly by design: the peripheral A2 and P2 resistances were fitted to the MRI targets, and the windows are ±1 SD wide.

### Future work

Patient-specific anatomies, autoregulation, and a 3D check of the flagged segments in a few representative survivors.

## Conclusion

A pulsatile circuit model, sampled from living MRA dimensions and robust across 13 sensitivity tests, shows that, in living anatomies, overload and high shear concentrate on the remaining A1 and the communicating arteries when a segment of the circle is missing.

## Data Availability

All model inputs are published values from the cited studies. The summary outputs behind every figure and table are given in the Supplementary material. The model and analysis code will be made publicly available on GitHub upon publication in a peer-reviewed journal.

https://doi.org/10.3889/oamjms.2017.160

https://doi.org/10.1038/jcbfm.2014.241

https://doi.org/10.1177/0271678X16629486

https://doi.org/10.1088/0967-3334/26/4/013

## Declarations

### Author contributions

BRS conceived the project and initiated and took part in the discussions that advanced it. NT and BRV developed the model and simulation pipeline, ran the simulations on the Carya cluster, and analysed the results. NT, BRV and BRS wrote the manuscript, and all authors approved the final version.

### Ethics

This study used only published, aggregate vessel dimensions and flow measurements from the cited studies. No participants were recruited and no individual-level data were used, so ethics approval was not required.

### Data availability

All model inputs are published values from the cited studies (Maaly and Ismail, 2011; Shatri et al., 2017; Zarrinkoob et al., 2015, 2016; Ford et al., 2005; Hillen et al., 1988). The summary outputs behind every figure and table are given in the Supplementary material.

### Code availability

The MATLAB model and analysis code will be made publicly available on GitHub upon publication of this work in a peer-reviewed journal.

### Use of generative AI

Generative AI was not used in the conception of the project, the development and debugging of the original steady-flow model code, the literature review, or the design of the analysis measures. In later stages, a generative AI assistant (Claude, Anthropic) was used to help write analysis and plotting scripts, check calculations and references, and draft and edit the text. The authors reviewed and verified all of this work and take full responsibility for the content.

## Acknowledgements

This work was completed in part with resources provided by the Research Computing Data Core at the University of Houston.

## Supplementary material

Tables S1–S5 are built directly from the run outputs. Run identifiers on the University of Houston Carya cluster: main run 10010885, analysed in 10071488; four-run comparison 10144088; cadaver runs 10010884, 10010886, 9016219 and 9016221. Cadaver results are reported here only.

**Table S1.** Overload at 2× / 3× / 4× (living, main run, % of survivors)

| Dataset | Variant | L MCA | R MCA | L A1 | R A1 | L A2 | R A2 |
|---|---|---|---|---|---|---|---|
| Maaly | A | 29.08 / 0.00 / 0.00 | 29.14 / 0.00 / 0.00 | 0.08 / 0.00 / 0.00 | 0.08 / 0.00 / 0.00 | 0.00 / 0.00 / 0.00 | 0.00 / 0.00 / 0.00 |
| Maaly | B | 15.06 / 0.00 / 0.00 | 13.97 / 0.00 / 0.00 | 0.02 / 0.00 / 0.00 | 0.00 / 0.00 / 0.00 | 0.00 / 0.00 / 0.00 | 0.00 / 0.00 / 0.00 |
| Maaly | C | 2.82 / 0.00 / 0.00 | 6.02 / 0.00 / 0.00 | 74.38 / 0.02 / 0.00 | — | 0.00 / 0.00 / 0.00 | 0.00 / 0.00 / 0.00 |
| Maaly | D | 21.52 / 0.00 / 0.00 | 21.55 / 0.00 / 0.00 | 0.01 / 0.00 / 0.00 | 0.01 / 0.00 / 0.00 | 0.00 / 0.00 / 0.00 | 0.00 / 0.00 / 0.00 |
| Maaly | E | 21.55 / 0.00 / 0.00 | 21.57 / 0.00 / 0.00 | 0.01 / 0.00 / 0.00 | 0.01 / 0.00 / 0.00 | 0.00 / 0.00 / 0.00 | 0.00 / 0.00 / 0.00 |
| Maaly | F | 6.63 / 0.00 / 0.00 | 5.20 / 0.00 / 0.00 | 0.00 / 0.00 / 0.00 | 0.00 / 0.00 / 0.00 | 0.00 / 0.00 / 0.00 | 0.00 / 0.00 / 0.00 |
| Shatri | A | 0.00 / 0.00 / 0.00 | 0.00 / 0.00 / 0.00 | 0.88 / 0.00 / 0.00 | 0.88 / 0.00 / 0.00 | 0.98 / 0.00 / 0.00 | 0.98 / 0.00 / 0.00 |
| Shatri | B | 0.00 / 0.00 / 0.00 | 0.00 / 0.00 / 0.00 | 0.24 / 0.00 / 0.00 | 0.00 / 0.00 / 0.00 | 0.01 / 0.00 / 0.00 | 0.01 / 0.00 / 0.00 |
| Shatri | C | 0.00 / 0.00 / 0.00 | 0.00 / 0.00 / 0.00 | 86.03 / 0.34 / 0.00 | — | 0.00 / 0.00 / 0.00 | 0.00 / 0.00 / 0.00 |
| Shatri | D | 0.00 / 0.00 / 0.00 | 0.00 / 0.00 / 0.00 | 0.18 / 0.00 / 0.00 | 0.17 / 0.00 / 0.00 | 0.12 / 0.00 / 0.00 | 0.12 / 0.00 / 0.00 |
| Shatri | E | 0.00 / 0.00 / 0.00 | 0.00 / 0.00 / 0.00 | 0.13 / 0.00 / 0.00 | 0.13 / 0.00 / 0.00 | 0.08 / 0.00 / 0.00 | 0.08 / 0.00 / 0.00 |
| Shatri | F | 0.00 / 0.00 / 0.00 | 0.00 / 0.00 / 0.00 | 0.00 / 0.00 / 0.00 | 0.00 / 0.00 / 0.00 | 0.00 / 0.00 / 0.00 | 0.00 / 0.00 / 0.00 |

**Table S2.**
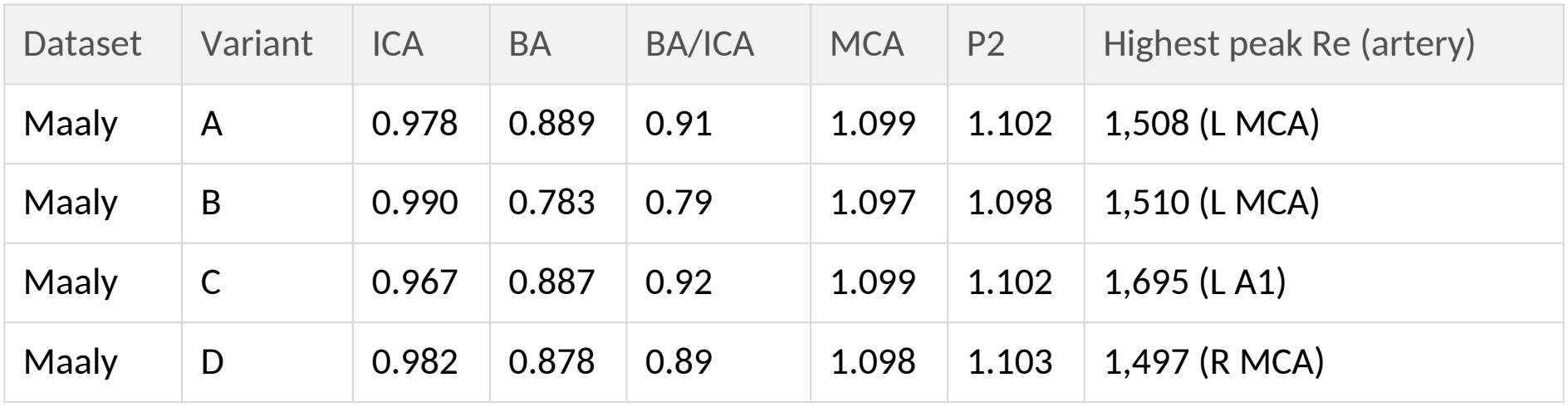
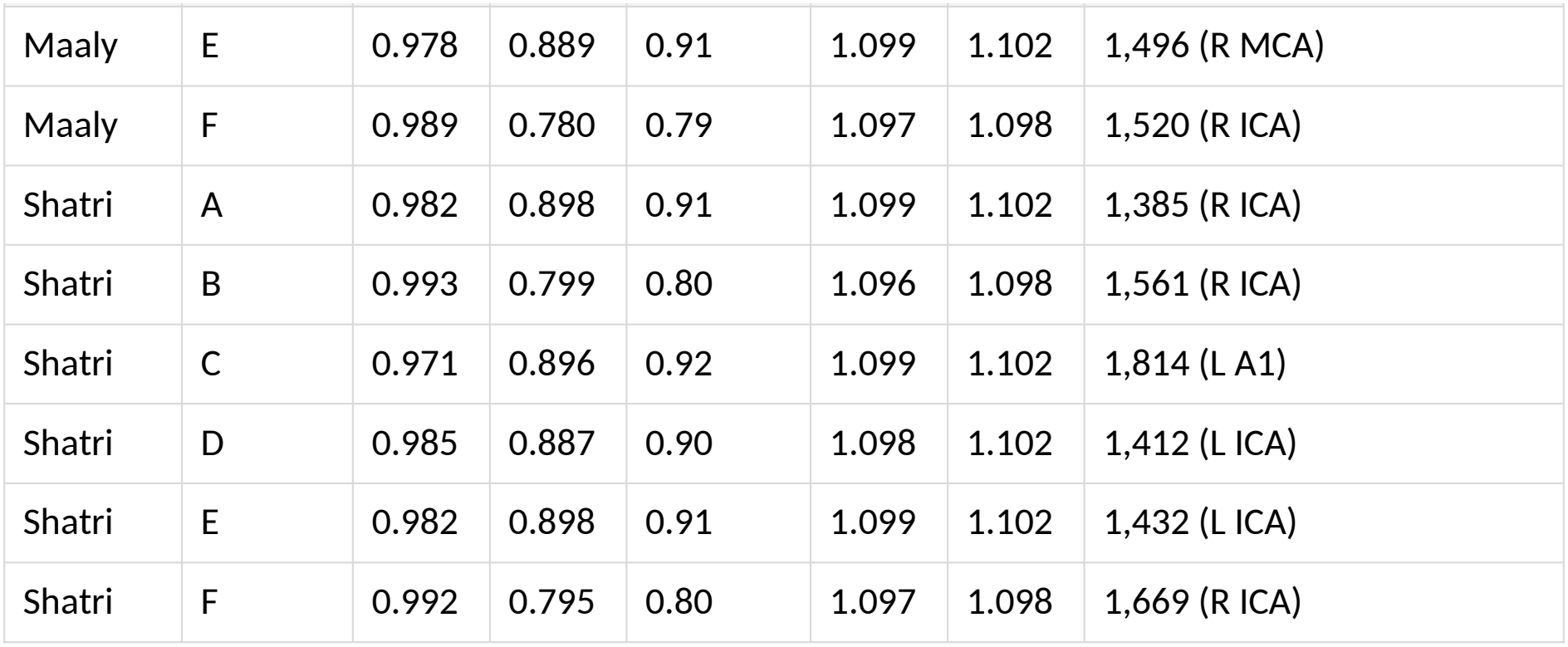
Pulsatility index and highest peak Reynolds number (living, main run; medians over survivors)

| Dataset | Variant | ICA | BA | BA/ICA | MCA | P2 | Highest peak Re (artery) |
|---|---|---|---|---|---|---|---|
| Maaly | A | 0.978 | 0.889 | 0.91 | 1.099 | 1.102 | 1,508 (L MCA) |
| Maaly | B | 0.990 | 0.783 | 0.79 | 1.097 | 1.098 | 1,510 (L MCA) |
| Maaly | C | 0.967 | 0.887 | 0.92 | 1.099 | 1.102 | 1,695 (L A1) |
| Maaly | D | 0.982 | 0.878 | 0.89 | 1.098 | 1.103 | 1,497 (R MCA) |
| Maaly | E | 0.978 | 0.889 | 0.91 | 1.099 | 1.102 | 1,496 (R MCA) |
| Maaly | F | 0.989 | 0.780 | 0.79 | 1.097 | 1.098 | 1,520 (R ICA) |
| Shatri | A | 0.982 | 0.898 | 0.91 | 1.099 | 1.102 | 1,385 (R ICA) |
| Shatri | B | 0.993 | 0.799 | 0.80 | 1.096 | 1.098 | 1,561 (R ICA) |
| Shatri | C | 0.971 | 0.896 | 0.92 | 1.099 | 1.102 | 1,814 (L A1) |
| Shatri | D | 0.985 | 0.887 | 0.90 | 1.098 | 1.102 | 1,412 (L ICA) |
| Shatri | E | 0.982 | 0.898 | 0.91 | 1.099 | 1.102 | 1,432 (L ICA) |
| Shatri | F | 0.992 | 0.795 | 0.80 | 1.097 | 1.098 | 1,669 (R ICA) |

**Table S3.** Four-run comparison, living datasets. Steady and pulsatile runs with the same sampling have identical survivors and mean-flow overload, as linearity requires; leaders are > 2× overload.

| Dataset | Variant | Survivors, uncorrelated | Survivors, correlated | Leader, uncorrelated | Leader, correlated | Max Re steady → pulsatile (corr.) |
|---|---|---|---|---|---|---|
| Maaly | A | 904,002 | 910,121 | L MCA 28.96% | R MCA 29.14% | 881 → 1,508 |
| Maaly | B | 755,929 | 767,521 | L MCA 15.72% | L MCA 15.06% | 882 → 1,510 |
| Maaly | C | 680,946 | 694,693 | L A1 69.51% | L A1 74.38% | 985 → 1,695 |
| Maaly | D | 615,487 | 632,123 | R MCA 21.02% | R MCA 21.55% | 874 → 1,497 |
| Maaly | E | 616,314 | 632,535 | R MCA 22.42% | R MCA 21.57% | 873 → 1,496 |
| Maaly | F | 573,077 | 585,052 | L MCA 7.25% | L MCA 6.63% | 910 → 1,520 |
| Shatri | A | 889,125 | 906,550 | L A2 0.84% | R A2 0.98% | 836 → 1,385 |
| Shatri | B | 708,503 | 749,624 | R ICA 0.30% | L A1 0.24% | 936 → 1,561 |
| Shatri | C | 634,122 | 674,286 | L A1 83.60% | L A1 86.03% | 1,054 → 1,814 |
| Shatri | D | 569,616 | 611,090 | L A2 0.10% | L A1 0.18% | 852 → 1,412 |
| Shatri | E | 571,917 | 611,480 | L A2 0.09% | R A1 0.13% | 864 → 1,432 |
| Shatri | F | 524,404 | 557,923 | R ICA 0.48% | R ICA 0.02% | 998 → 1,669 |

**Table S4.** Cadaver datasets (supplementary only) Cadaver datasets: Hillen (1986), Iqbal (2013) and Karatas et al. (2016). Cadaver diameters converted from outer to lumen (Thiyagarajah et al., 2025). Leader = artery overloaded (> 2×) in the most survivors. The stage C left A1 result holds in all five datasets. In the cadaver datasets the pulse pushes a small share of models above Re 2,300 (Hillen 3.85%, Karatas 0.59%; maximum 3,820); no living model does.

| Dataset | Variant | Survivors | Leader, correlated pulsatile | Leader, uncorrelated | Highest-shear artery (% of survivors) | Max peak Re |
|---|---|---|---|---|---|---|
| Hillen | A | 655,445 | L MCA 12.3% | L ICA 20.4% | R A2 (15%) | 3,500 |
| Hillen | B | 162,331 | L MCA 4.8% | R ICA 23.6% | R PCoA (36%) | 3,621 |
| Hillen | C | 131,376 | L A1 53.9% | L A1 38.3% | ACoA (56%) | 3,820 |
| Hillen | D | 95,987 | R MCA 5.0% | L ICA 20.5% | R P1 (29%) | 3,103 |
| Hillen | E | 115,746 | R MCA 4.5% | R ICA 20.7% | R A1 (17%) | 3,189 |
| Hillen | F | 102,976 | R ICA 2.9% | R ICA 23.0% | R PCoA (32%) | 3,368 |
| Iqbal | A | 771,778 | L A2 8.4% | R ICA 15.8% | R A2 (24%) | 2,122 |
| Iqbal | B | 360,404 | R ICA 3.0% | R ICA 19.9% | R PCoA (45%) | 2,289 |
| Iqbal | C | 322,412 | L A1 62.1% | L A1 51.3% | ACoA (70%) | 2,448 |
| Iqbal | D | 284,187 | L A2 2.9% | R ICA 15.0% | L A2 (22%) | 2,064 |
| Iqbal | E | 291,673 | L A2 3.2% | L ICA 15.5% | L A2 (22%) | 2,091 |
| Iqbal | F | 258,123 | R ICA 3.3% | R ICA 21.0% | R PCoA (41%) | 2,238 |
| Karatas | A | 655,784 | R MCA 26.1% | L MCA 24.2% | R A2 (26%) | 2,521 |
| Karatas | B | 157,449 | L MCA 15.5% | R ICA 18.8% | R PCoA (35%) | 2,760 |
| Karatas | C | 135,566 | L A1 44.4% | L A1 35.7% | ACoA (51%) | 2,890 |
| Karatas | D | 113,778 | R MCA 15.6% | L ICA 14.8% | L A2 (24%) | 2,349 |
| Karatas | E | 122,193 | R MCA 16.2% | L ICA 14.8% | L A2 (26%) | 2,528 |
| Karatas | F | 100,254 | L MCA 4.5% | R ICA 19.0% | R PCoA (30%) | 2,723 |

**Table S5.** Representative-anatomy check (Figure 14b) One anatomy per dataset with every vessel at the dataset mean, solved by an independent Python implementation of the periodic RC solver, against the population medians of the main run (peak wall shear, Pa).

| Quantity | Maaly, representative | Maaly, population | Shatri, representative | Shatri, population |
|---|---|---|---|---|
| ACoA, variant C | 45.3 | 44.9 | 20.9 | 21.3 |
| R PCoA, variant B | 26.6 | 27.0 | 24.9 | 26.3 |
| L A1, variant C | 19.7 | 19.7 | 15.5 | 15.5 |
| MCA, variant A | 8.7 | 8.8 | 3.6 | 3.7 |
| BA, variant A | 4.2 | 4.2 | 3.4 | 3.4 |

**Table S6.** Sensitivity analyses (living, final model, 1,000,000 anatomies per test) Jobs 10231864–10231876, analysed in job 10290210 with the same functions as the main run (job 10071488). “Unchanged” counts dataset-by-stage cells (2 × 6) whose leading artery is the same artery type as in the main run. Shear and Re are peak values; survivors and mean-flow results are identical to the main run for the stiffness and ACoA cut-off tests.

| Test | Survivors A, Maaly / Shatri | Survivors F | L A1 > 2× at C (%) | Maaly MCA > 2×, max (%) | Overload leader unchanged (of 12) | Top-shear artery unchanged (of 12) | ACoA shear at C, median Pa | R PCoA shear at B, median Pa | Max peak Re | BA/ICA PI, A |
|---|---|---|---|---|---|---|---|---|---|---|
| Main run | 910,121 / 906,550 | 585,052 / 557,923 | 74.4 / 86.0 | 29.1 | 12 | 12 | 44.9 / 21.3 | 27.0 / 26.3 | 1,695 / 1,814 | 0.911 |
| E = 2.8 MPa | 910,121 / 906,550 | 585,052 / 557,923 | 74.4 / 86.0 | 29.1 | 12 | 12 | 44.9 / 21.2 | 26.9 / 26.3 | 1,693 / 1,812 | 0.901 |
| E = 13.8 MPa | 910,121 / 906,550 | 585,052 / 557,923 | 74.4 / 86.0 | 29.1 | 12 | 12 | 44.8 / 21.2 | 26.8 / 26.2 | 1,692 / 1,811 | 0.894 |
| Seed 2 | 910,394 / 906,819 | 585,048 / 557,706 | 74.4 / 85.9 | 29.1 | 12 | 12 | 44.9 / 21.2 | 27.0 / 26.4 | 1,703 / 1,863 | 0.911 |
| Seed 3 | 910,378 / 906,835 | 586,637 / 559,508 | 74.4 / 85.9 | 29.1 | 12 | 12 | 44.9 / 21.2 | 27.0 / 26.3 | 1,701 / 1,797 | 0.911 |
| L–R corr. 0.4 | 906,283 / 899,389 | 578,969 / 541,698 | 71.9 / 85.5 | 27.9 | 12 | 12 | 45.0 / 21.3 | 27.0 / 26.3 | 1,719 / 1,786 | 0.911 |
| L–R corr. 0.65 | 907,672 / 903,528 | 581,878 / 550,591 | 72.3 / 85.6 | 27.4 | 12 | 12 | 44.9 / 21.3 | 27.0 / 26.3 | 1,704 / 1,829 | 0.911 |
| L–R corr. 0.9 | 909,693 / 905,832 | 584,614 / 556,274 | 72.8 / 85.7 | 26.8 | 12 | 11 | 44.9 / 21.3 | 27.0 / 26.4 | 1,730 / 1,807 | 0.911 |
| L–R corr. 1 | 911,854 / 907,682 | 587,247 / 558,729 | 72.9 / 85.8 | 26.6 | 12 | 9 | 44.9 / 21.2 | 27.0 / 26.3 | 1,687 / 1,796 | 0.911 |
| Pressure SD 0 | 1,000,000 / 1,000,000 | 1,000,000 / 999,999 | 74.4 / 86.0 | 29.1 | 12 | 12 | 44.6 / 21.2 | 26.5 / 26.6 | 1,334 / 1,518 | 0.910 |
| Pressure SD 20 mmHg | 718,795 / 711,159 | 215,865 / 198,967 | 74.0 / 86.0 | 29.4 | 12 | 12 | 45.3 / 21.4 | 27.5 / 26.7 | 1,728 / 1,828 | 0.912 |
| ACoA floor 0.01 cm | 910,121 / 906,550 | 585,052 / 557,923 | 74.4 / 86.0 | 29.1 | 12 | 12 | 44.9 / 21.3 | 27.0 / 26.3 | 1,695 / 1,814 | 0.911 |
| ACoA floor 0.02 cm | 910,121 / 906,550 | 585,052 / 557,923 | 74.4 / 86.0 | 29.1 | 12 | 12 | 44.9 / 21.3 | 27.0 / 26.3 | 1,695 / 1,814 | 0.911 |
| ACoA floor 0.04 cm | 910,121 / 906,550 | 585,052 / 557,923 | 74.4 / 86.0 | 29.1 | 12 | 12 | 44.9 / 21.3 | 27.0 / 26.3 | 1,695 / 1,814 | 0.911 |

The three cells where the top-shear artery changed (L–R corr. 0.9 and 1, Maaly A, D, E) are complete or near-complete circles in which the MCA and A1 lead in 15–22% of models each, so the leader swaps between near-tied candidates.

